# Treadmill-estimated exercise capacity and blood-chemistry biological age in 12,415 working adults: the role of biomarker composition

**DOI:** 10.64898/2026.11.29.26369209

**Authors:** Jonathan Rabinowitz, David Erez, Ohad Green, Shawn Portal, Itzhak Shapira, Ori Rogowski, Sharon Toker

## Abstract

**Background:** The relevance of biological-age measures to fitness may depend on biomarker composition and responsiveness to change. We examined cross-sectional and longitudinal associations between exercise-test-estimated fitness and blood-based biological-age acceleration.

**Methods:** This observational study included 12,415 adults aged 20–75 years attending periodic health examinations in Israel during 2002–2013. Exercise capacity was standardized for age and sex. Biological-age acceleration was derived from externally trained Klemera–Doubal models; a six-biomarker specification was primary. Models adjusted for demographic, lifestyle, and body mass index covariates. Within-person analyses included 5,010 participants (13,026 observations); registry-linked analyses evaluated mortality.

**Results:** Each SD higher fitness was associated with 1.30 years lower six-biomarker acceleration (95% CI, −1.48 to −1.11); the highest versus lowest quintile differed by −3.47 years (95% CI, −4.05 to −2.88). Associations persisted after waist-circumference adjustment and health-status restriction. The nine-biomarker association was smaller (−0.18 years; 95% CI, −0.29 to −0.06). Over a median 4.1 years, within-person fitness changes were not clearly associated with six-biomarker acceleration (β = −0.106; 95% CI, −0.342 to 0.129). Longitudinal associations were positive for nine-biomarker acceleration and inverse for cardiometabolic and 11-biomarker specifications. Six- and nine-biomarker acceleration both predicted mortality (87 and 83 deaths; hazard ratios per SD, 1.34 [95% CI, 1.14–1.58] and 1.39 [95% CI, 1.16–1.66]).

**Conclusions:** Higher fitness was associated with lower blood-based biological-age acceleration, but the magnitude and direction of associations depended on biomarker composition. Prognostic validity and responsiveness should be evaluated separately before biological-age measures are used to assess fitness interventions or infer slower aging.

## 1. Introduction

Biological age estimated from routine blood biomarkers, a weighted combination of clinical laboratory values expressed in years on the scale of chronological age, integrates information across physiological systems to characterize differences in health status among individuals of the same chronological age. Measures such as the Klemera–Doubal method (KDM) biological age [1] and clinical PhenoAge [2] have shown associations with morbidity and mortality, supporting their use in studies of potentially modifiable determinants of healthy aging [3]. However, biological age measures differ in their biomarker composition, statistical construction, and predictive performance. Moreover, age acceleration derived from a cross-sectional biological age estimate represents deviation from an age-expected value rather than a direct measurement of the rate of aging [4]. These distinctions are important when interpreting associations between biological age and physical activity or fitness.

Physical activity has been associated with lower biological age estimates, although findings vary across measurement approaches. A systematic review of 44 studies encompassing 145,465 participants reported inverse associations between physical activity and deoxyribonucleic acid (DNA) methylation-based aging measures; however, only seven cross-sectional studies contributed to the quantitative meta-analysis [5]. Each standard deviation (SD) higher activity was associated with 0.03 SD lower Horvath [6] epigenetic age acceleration and 0.09 SD lower GrimAge [7] acceleration, whereas associations with Hannum [8] and DNA methylation-based PhenoAge [2] acceleration were not statistically significant. These findings suggest modest, measure-dependent associations and underscore the need to distinguish epigenetic measures from biological age algorithms based on routine blood chemistry.

Cardiorespiratory fitness provides a complementary perspective on the relationship between physical activity and biological aging. Physical activity describes behavior, whereas fitness reflects physiological capacity influenced by habitual activity, genetic factors, body composition, and health status. Exercise testing provides a performance-based assessment that avoids reliance on recalled activity, and treadmill-derived exercise capacity has been shown to predict mortality [9]. Nevertheless, workload-estimated exercise capacity differs from maximal oxygen uptake (*V̇O*_2_*max*) measured directly through respiratory gas analysis. In a National Health and Nutrition Examination Survey (NHANES) analysis of 3,069 adults aged 20–49 years, including 1,429 women, treadmill-estimated fitness was inversely associated with phenotypic age acceleration, and subgroup analyses examined variations by sex and obesity status [10]. Larger studies spanning a broader adult age range can extend these findings by examining the shape of the association, its persistence after adjusting for adiposity, and its consistency across demographic groups.

Biomarker composition may also influence the association between fitness and biological age. KDM can be implemented with alternative biomarker panels, and a KDM specification using biomarkers in clinical PhenoAge remains algorithmically distinct from PhenoAge itself [3]. Individual biomarkers reflect multiple physiological processes; consequently, their relationships with fitness may differ from their relationships with chronological age. Comparing alternative panels can help determine whether a fitness association is broadly consistent or depends on specific components. Such comparisons require independent evaluation because a stronger association with fitness does not, by itself, establish greater validity as an aging measure. Evidence that no clinical-chemistry aging metric consistently outperforms others across cohorts and health outcomes further supports examining the robustness of associations across specifications [11].

Longitudinal assessment provides another important extension of cross-sectional evidence. Associations between individuals may reflect stable physiological differences, health-related selection, or residual confounding and need not correspond to associations between within-person changes. Repeated exercise tests and biomarker measurements therefore allow us to examine whether changes in exercise capacity track changes in biological age. Mortality linkage provides complementary evidence of prognostic relevance, although mortality associations alone cannot establish that a biological age measure captures exercise-induced changes in aging.

We examined these questions in adults aged 20–75 years who attended periodic employer-sponsored health examinations at the Tel Aviv Sourasky Medical Center. Among 14,150 participants with valid exercise-capacity estimates from Bruce protocol stress testing, 12,415 had complete data for the primary analyses, and 5,010 contributed two or more visits with exercise testing and biomarker data. We evaluated associations between treadmill-estimated exercise capacity and biological age acceleration using a modified six-biomarker KDM specification and a nine-biomarker KDM specification including the biomarkers used in clinical PhenoAge. Additional analyses examined nonlinearity, adiposity adjustment, variation by age and sex, and sensitivity to exclusion of prevalent disease. We also assessed whether within-person changes in exercise capacity were associated with changes in biological age and evaluated the prognostic relevance of the biological age measures by linking them to mortality in the eligible follow-up sample.

## 2. Methods

### 2.1. Study design and participants

This observational study used data from the Tel Aviv Medical Center Inflammation Survey, a registered databank of adults who attended periodic health examinations at the Tel Aviv Sourasky Medical Center primarily through employer-sponsored screening programs [12, 13]. Examinations conducted between 2002 and 2013 included fasting blood tests, anthropometric measurements, a self-administered questionnaire, and, for most participants, an exercise stress test.

The databank comprised 48,788 visits from 19,422 participants. Of these, 19,370 were aged 20–75 years at their first examination and were eligible for this study. When recorded age was missing, age was calculated from year of birth. Valid exercise-capacity estimates were available for 14,150 participants, of whom 13,037 had sufficient biomarker data to calculate six-biomarker biological age. The primary analytical sample comprised 12,415 participants with complete data on smoking, alcohol consumption, education, and body mass index (BMI). Self-reported exercise frequency was available for 12,384 participants.

Among participants in the primary analytical sample, 5,010 had at least two visits with valid exercise-capacity estimates, six-biomarker biological age, and BMI measurements. These participants contributed 13,026 observations to the primary within-person analysis. Sample sizes for alternative biological-age specifications depended on biomarker availability. Mortality analyses used separate samples defined by baseline exposure availability and eligibility for registry follow-up. Fig. 1 summarizes participant selection, and Online Resource 1 provides the Strengthening the Reporting of Observational Studies in Epidemiology checklist. Reasons for the absence of an exercise test or a valid exercise-capacity estimate were not recorded.

**Fig. 1.**
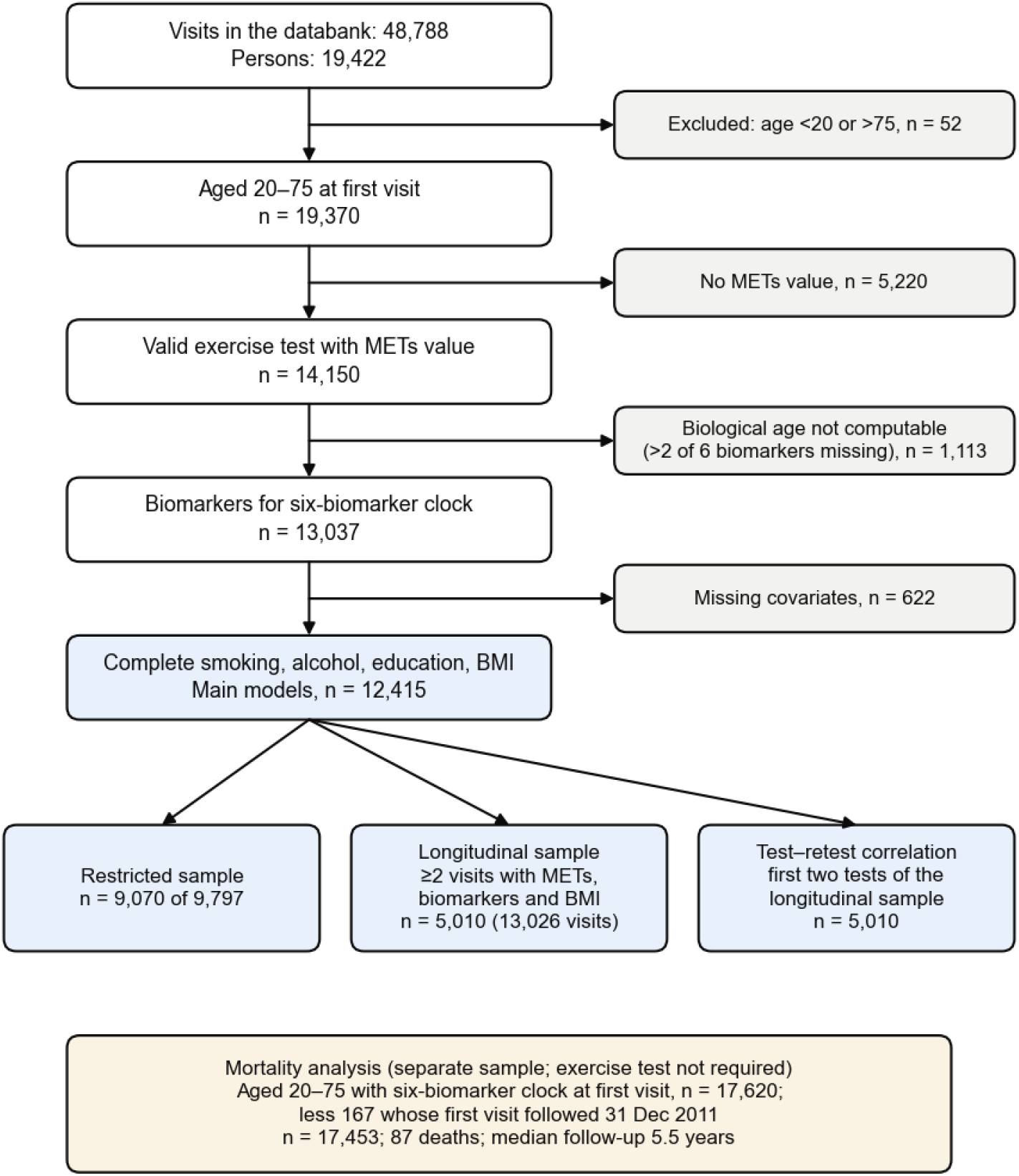
Participant selection for cross-sectional, longitudinal, and mortality analyses. Participant flow from the source databank through age eligibility, availability of exercise-capacity estimates, availability of sufficient biomarkers to calculate six-biomarker KDM biological age, and complete primary-model covariates. Biological age was calculated when at least four of the six biomarkers were available. The primary analytical sample included 12,415 participants. The restricted sample included 9,070 participants who met the specified health and laboratory criteria and had complete covariates. The longitudinal sample included 5,010 participants contributing 13,026 eligible visits; the first two fitness measurements from these participants were also used to assess temporal reproducibility. The separate primary mortality sample included 17,453 participants with biological-age estimates and eligible follow-up through December 31, 2011; exercise testing was not required. Reasons for missing exercise-capacity estimates were unavailable. BMI, body mass index; KDM, Klemera–Doubal method; METs, metabolic equivalents.

The Tel Aviv Medical Center Helsinki Committee approved the study (approval numbers 0491-17 and 02-049), and participants provided written informed consent [13].

### 2.2. Measures

#### 2.2.1. Exercise-capacity assessment

A trained technician estimated exercise capacity during an exercise stress test conducted according to the Bruce treadmill protocol, in which treadmill speed and incline increase at 3-minute stages, with contemporaneous electrocardiographic review by a cardiologist [12, 14]. The Quinton Q-Stress system recorded exercise capacity in metabolic equivalents (METs) [13]. Tests were generally terminated when participants exceeded 85% or 90% of age-predicted maximal heart rate (HR_max_ [beats per minute]), calculated as 220 minus age (years). Accordingly, the exposure represents exercise-test-estimated capacity rather than *V̇O*_2_*max* measured by respiratory gas analysis.

Test modality was documented for 38% of visits with a valid MET value; 99.8% of documented tests used a treadmill. Bicycle testing accounted for a minority of examinations and rarely produced a recorded MET value. Modality could not be confirmed for visits without documentation.

To account for age- and sex-related differences, we regressed first-visit MET values on age separately within each sex in the exercise-tested cohort. We divided the residuals by their sex-specific SDs, corresponding to 2.87 METs in men and 2.38 METs in women. The resulting measure, hereafter termed fitness, represents exercise capacity relative to the age- and sex-expected value. We applied the baseline regression equations and standardization parameters to subsequent visits.

We analyzed fitness continuously and in quintiles defined in the exercise-tested cohort. Quintile boundaries were −0.80, −0.21, 0.24, and 0.77 SD; tied MET values resulted in unequal group sizes. We applied the same boundaries to the primary and restricted analytical samples. We assessed temporal reproducibility by correlating the first two fitness measurements among the 5,010 participants in the primary longitudinal sample. Because examinations were separated by intervals long enough to allow physiological change, we did not interpret this correlation as a pure measure of technical reliability.

#### 2.2.2. Biological age estimation

We calculated biological age using the Klemera–Doubal method (KDM), which combines biomarkers according to their associations with chronological age and their residual variability in a reference population [1]. Sex-specific parameters were trained using nonpregnant participants aged 30–75 years in the Third National Health and Nutrition Examination Survey (NHANES III) and implemented using the BioAge R package [3]. We then applied these parameters to the study cohort. Application to participants aged 20–29 years involved extrapolation beyond the training age range. As a sensitivity analysis, we retrained the six-biomarker specification on NHANES III participants aged 20–75 years (n = 13,228) and repeated the main models.

#### 2.2.3. Primary and nine-biomarker specifications

The primary six-biomarker specification comprised glucose, log-transformed C-reactive protein (CRP), lymphocyte percentage, red cell distribution width, alkaline phosphatase, and white blood cell count. CRP was measured with a high-sensitivity assay; laboratory methods are described in the databank’s earlier publications [12, 13].

A nine-biomarker specification additionally included albumin, creatinine, and mean corpuscular volume. This panel corresponds to the biomarkers used to develop clinical PhenoAge [2], but the present analysis applied the KDM algorithm rather than the published clinical PhenoAge algorithm.

We excluded albumin, creatinine, and mean corpuscular volume from the primary specification before the fitness analyses because these biomarkers may reflect conditioning-related characteristics, including muscle mass, plasma volume, and erythrocyte characteristics. We treated this rationale as a hypothesis about biomarker composition, rather than evidence that the six-biomarker specification provides a more valid measure of aging. We therefore evaluated the nine-biomarker specification alongside the primary measure.

#### 2.2.4. Biomarker preprocessing and age acceleration

Laboratory values outside physiologically possible ranges (for example, zero or negative counts, glucose < 40 mg/dL, creatinine > 5 mg/dL, and mean corpuscular volume < 60 or > 120 fL) were coded as missing; this affected 33 of 295,202 values (0.011%) and none of the six primary biomarkers in the primary analytical sample (Online Resource 4). Before applying the NHANES III parameters, we winsorized each biomarker at the cohort-specific 0.5th and 99.5th percentiles, replacing values outside these limits with the corresponding percentile values. Winsorization replaced 0.94% of values; 651 participants in the primary analytical sample (5.2%) had at least one primary biomarker winsorized. This procedure retained participants and did not alter the externally trained parameters.

We calculated biological age when no more than two biomarkers were missing. In the primary analytical sample, 11,242 participants had all six biomarkers, 949 had five, and 224 had four. We repeated the primary cross-sectional model among participants with all six biomarkers available and examined estimates calculated from unwinsorized biomarkers.

We defined biological-age acceleration as the residual from regressing KDM biological age on a cubic polynomial of chronological age and sex. We fitted this regression across all visits with an available biological-age estimate. Positive residuals indicated biological age above the age- and sex-expected value, whereas negative residuals indicated biological age below that value. We expressed acceleration in years and interpreted it as relative biological-age deviation, rather than a directly observed rate of aging.

#### 2.2.5. Covariates and self-reported exercise

Questionnaire-derived covariates included smoking status (never, former, or current), alcohol consumption (any or none), and years of education. We calculated weekly alcohol quantity from drinking frequency and the number of glasses consumed per occasion. Trained nurses measured height, weight, and waist circumference. We calculated BMI as weight in kilograms divided by height in meters squared.

Health information included physician-diagnosed hypertension, diabetes, and cardiovascular disease. Supplementary variables included fruit and vegetable servings during the preceding two days and current use of lipid-lowering, glucose-lowering, and anti-inflammatory medications.

We recorded self-reported exercise as sessions per week and minutes per session. We analyzed exercise frequency as sessions per week, assigning zero to non-exercisers. We evaluated exercise frequency separately from the primary adjustment set, including models with mutual adjustment for fitness and self-reported exercise.

### 2.3. Statistical analysis

#### 2.3.1. Cross-sectional associations

We estimated baseline associations between fitness and biological-age acceleration using linear regression with heteroskedasticity-consistent HC3 standard errors. Four sequential adjustment models were fitted:

**Model 1:** Chronological age, age squared, and sex.
**Model 2:** Model 1 plus smoking status, alcohol consumption, and education.
**Model 3:** Model 2 plus BMI.
**Model 4:** Model 3 plus separate indicators for diagnosed hypertension, diabetes, and cardiovascular disease.

Model 3 was the primary model. Model 4 assessed sensitivity to additional adjustment for prevalent disease. We did not interpret differences between models as identifying causal pathways.

We examined the shape of the association using fitness quintiles, with the lowest quintile as the reference, and a restricted cubic spline with four knots. A likelihood-ratio test compared the spline specification with the linear specification. We also compared six- and nine-biomarker associations in participants with both measures available, using identical covariates and fitness scaling.

Coefficients were expressed as years of biological-age acceleration per SD of fitness. We calculated standardized outcome coefficients by dividing the coefficient by the SD of acceleration in the relevant analytical sample. The primary sample SD was 10.52 years, with corresponding values of 10.82 years in men and 9.97 years in women.

Incremental explained variance was calculated as the increase in R² when fitness or BMI was added last to Model 3 in the same participants. We calculated partial R² as the corresponding increase in R² divided by one minus the R² of the model omitting that term.

#### 2.3.2. Effect modification

We evaluated effect modification by sex, age, and BMI by adding fitness-by-sex, fitness-by-age, and fitness-by-BMI product terms to Model 3. The pooled sex-interaction model constrained the remaining covariate effects to be equal between men and women. We additionally fitted a fully interacted model allowing all covariate effects to differ by sex, permitting comparison with separately fitted sex-stratified models.

We assessed age-related variation using a fitness-by-continuous-age interaction, with age expressed per decade, and models stratified into ages 20–29, 30–39, 40–49, 50–59, and 60–75 years. Age-stratified models retained age and age squared. We also examined sex-specific estimates within age categories.

We assessed BMI-related variation using a fitness-by-obesity interaction, comparing BMI ≥30 with <30 kg/m², and a joint interaction test across three BMI categories: <25, 25–29.9, and ≥30 kg/m². Pooled interaction models retained continuous BMI. BMI-stratified models initially omitted continuous BMI; sensitivity analyses retained continuous BMI within each stratum.

Among women, we examined a fitness interaction with age <50 versus ≥50 years as an imperfect proxy for menopausal status [15].

#### 2.3.3. Restricted-sample analyses

We repeated the principal cross-sectional analyses in a restricted sample excluding participants reporting cardiovascular disease, stroke, diabetes defined by diagnosis or medication use, cancer, neurological disease, rheumatic disease, peripheral vascular or occlusive disease, chronic fatigue, or a mental health diagnosis. Participants were also excluded if fasting glucose was outside 70–125 mg/dL (approximately 3.9–6.9 mmol/L) or serum sodium was outside 135–145 mmol/L. The restricted sample comprised 9,070 participants.

These criteria identified 9,797 participants in the exercise-tested cohort, of whom 9,070 had complete model covariates. Additional sensitivity analyses omitted the glucose restriction and then both the glucose and sodium restrictions.

#### 2.3.4. Longitudinal associations

We evaluated within-person associations using individual fixed-effects regression among participants with at least two eligible visits. We regressed biological-age acceleration on fitness, age, and BMI after person-level demeaning, accounting for time-invariant participant characteristics. Standard errors were clustered by participant.

We conducted fixed-effects analyses for six-biomarker, nine-biomarker, cardiometabolic, and 11-biomarker KDM specifications. We additionally compared the six- and nine-biomarker estimates in the same longitudinal sample.

Separate linear mixed-effects models evaluated whether baseline fitness was associated with subsequent trajectories of six- and nine-biomarker acceleration. Models included participant-specific random intercepts and slopes, baseline fitness, time since the first test (years), and a baseline fitness-by-time interaction. We adjusted models for baseline age, age squared, sex, smoking, alcohol consumption, education, and BMI, and fitted them using restricted maximum likelihood with Satterthwaite degrees of freedom.

We summarized the number of eligible visits, intervals between examinations, and first-to-last change in fitness to characterize the longitudinal observations.

#### 2.3.5. Mortality associations

We ascertained all-cause mortality by linking to the national death registry through December 31, 2011. Because examinations continued beyond this date, we restricted mortality analyses to participants with eligible baseline examinations and available follow-up. Follow-up began at the first examination and ended at death or the registry cutoff.

Biological-age mortality analyses did not require an exercise test. The primary six-biomarker analysis included 17,453 participants aged 20–75 years with baseline biological-age estimates and follow-up. Of the 19,162 eligible participants whose first examination preceded the registry cut-off, 97 died during follow-up; 87 of these deaths occurred among participants with a six-biomarker estimate, 83 among those with a nine-biomarker estimate, and 73 among those with a valid exercise-capacity estimate, and the remaining deaths occurred among participants without sufficient biomarkers for any biological-age estimate. Sample sizes for other specifications depended on available exposure data.

Cox proportional hazards models estimated associations between biological-age acceleration and mortality, adjusting for age and sex. Fitness–mortality models adjusted for age, sex, BMI, and smoking. Hazard ratios were expressed per SD of the exposure in the respective mortality sample. We also examined six- and nine-biomarker associations in a common sample with all six evaluated biological-age specifications available.

These analyses assessed prognostic associations. We did not interpret similar hazard ratios as demonstrating equivalent predictive performance.

#### 2.3.6. Sensitivity analyses

**Biomarker composition.** We evaluated the influence of individual components by adding albumin, creatinine, and mean corpuscular volume to the six-biomarker specification singly and in pairs and by removing retained biomarkers individually. Marker-composition comparisons used a common sample.

An additional analysis used hemoglobin-adjusted albumin. Within each sex, baseline albumin was regressed on hemoglobin and age. Albumin values were then adjusted to the sex-specific mean hemoglobin by subtracting the fitted hemoglobin contribution. This procedure assessed sensitivity to hemoglobin adjustment and did not directly measure or correct plasma volume.

Individual-biomarker analyses examined within-person associations with fitness. We expressed biomarker changes in SD units and signed them according to each biomarker’s sex-specific association with age in the NHANES III training data, so positive coefficients represented associations in the older-age direction.

**Alternative biological-age specifications.** We examined three additional KDM specifications. First, we trained a six-biomarker specification within the cohort using five-fold cross-fitting, with each participant’s parameters estimated from the other four folds. Because cohort estimation produced a negative KDM scale parameter, we fixed the scale parameter at its sex-specific NHANES III value.

Second, an 11-biomarker specification implemented using BioAge included albumin, alkaline phosphatase, CRP, total cholesterol, creatinine, systolic blood pressure, blood urea nitrogen, uric acid, lymphocyte percentage, mean corpuscular volume, and white blood cell count. Glycated hemoglobin was unavailable.

Third, a cardiometabolic specification included biomarkers available in both the cohort and NHANES III that correlated with chronological age at r ≥ .10 in both sexes: glucose, total cholesterol, low-density lipoprotein cholesterol, triglycerides, γ-glutamyltransferase, and systolic and diastolic blood pressure. This selection criterion was informed by earlier KDM work [16].

We evaluated cross-sectional and mortality associations for these specifications, as well as longitudinal associations as described above.

**Estimation procedures, adiposity, and additional covariates.** Sensitivity analyses used unwinsorized biomarkers, additional winsorization of biological-age acceleration and the continuous model variables fitness, BMI, and education at the 0.5th and 99.5th percentiles, and Huber robust regression. Because a METs value was missing for 27% of eligible participants, we compared participants with and without a value, tested the missing-completely-at-random assumption with Little’s test [17], and repeated the primary model after inverse-probability weighting for the probability of having a valid value and after multiple imputation of missing covariates (20 imputations; mice package [18]). We also compared participants in the longitudinal sample with the remaining primary-sample participants and tested whether the fitness association differed between them (Online Resource 4).

Among participants with waist measurements, we compared the lifestyle-adjusted fitness coefficient before and after adding BMI, waist circumference, or both. We calculated percentage attenuation from the reduction in coefficient magnitude, with 95% confidence intervals obtained from 500 participant-level bootstrap resamples. We interpreted these comparisons as statistical attenuation rather than proportions of a causal effect mediated by adiposity.

Additional models adjusted for log-transformed weekly alcohol quantity and fruit and vegetable intake. Exclusion analyses removed users of lipid-lowering, glucose-lowering, or anti-inflammatory medications; participants with anemia (hemoglobin <130 g/L in men or <120 g/L in women); and participants with CRP ≥10 mg/L, a level that may indicate acute infection or inflammation at the time of examination.

We evaluated mutual adjustment for fitness and self-reported exercise frequency among participants with both measures. Changes in coefficients were interpreted as changes in conditional associations rather than evidence of mediation. We also clustered standard errors by examination date to assess sensitivity to shared examination-day factors. Examination date was the only available proxy for employer-related clustering.

**Exploratory bias analyses.** We calculated exploratory E-values for the highest-versus-lowest fitness quintile contrast and the association per SD of fitness. The E-value is the minimum strength of association, on the risk-ratio scale, that an unmeasured confounder would need with both fitness and biological-age acceleration, conditional on measured covariates, to fully explain away an observed association [19]. We converted standardized differences, calculated using the fully adjusted model’s residual SD of 9.9 years, to approximate risk ratios using RR ≈ exp(0.91d). Because the outcome was continuous, interpretation of the resulting E-values depended on the conversion assumptions.

An illustrative measurement-error sensitivity calculation divided the primary fitness coefficient by the observed correlation between the first two fitness measurements. We interpreted this calculation cautiously because the correlation reflects both measurement error and genuine change between examinations.

### 2.4. Statistical reporting and software

Continuous variables were summarized using means and SDs or medians and interquartile ranges, as appropriate. We summarized categorical variables using counts and percentages. We reported estimates with 95% confidence intervals, and statistical tests were two-sided.

We calculated biological age using R and the BioAge package. Statistical analyses were conducted in R 4.6 using the sandwich, lmtest, survival, lme4, lmerTest, and MASS packages. Analysis code and manuscript text were developed with assistance from Claude Fable 5.1 (Anthropic), accessed through the Claude Code desktop application in November 2026. The authors reviewed the generated material and take responsibility for the analyses and manuscript.

## 3. Results

### 3.1. Participants and baseline characteristics

Of 19,370 participants aged 20–75 years at their first examination, 14,150 had a valid exercise-capacity estimate, and 13,037 had sufficient biomarker data to calculate six-biomarker KDM biological age. The primary analytical sample comprised 12,415 participants with complete covariate data, including 7,783 men and 4,632 women (37.3%; Fig. 1). Among these participants, 11,242 (90.6%) had measurements for all six biomarkers, 949 had five, and 224 had four.

Descriptive statistics in Table 1 refer to the exercise-tested cohort of 14,150 participants. Mean age was 44.7 years (SD 10.9), and 37% were women. Mean exercise capacity was 12.8 METs (SD 3.1) in men and 10.2 METs (SD 2.5) in women. Across increasing fitness quintiles, mean BMI decreased from 28.2 to 24.8 kg/m², waist circumference decreased from 95.0 to 86.2 cm, and self-reported exercise increased from 1.2 to 2.7 sessions per week. Current smoking prevalence differed little across quintiles (16% in the lowest and 18% in the highest). Mean six-biomarker age acceleration decreased from 3.6 years in the lowest fitness quintile to −2.5 years in the highest.

**Table 1.**
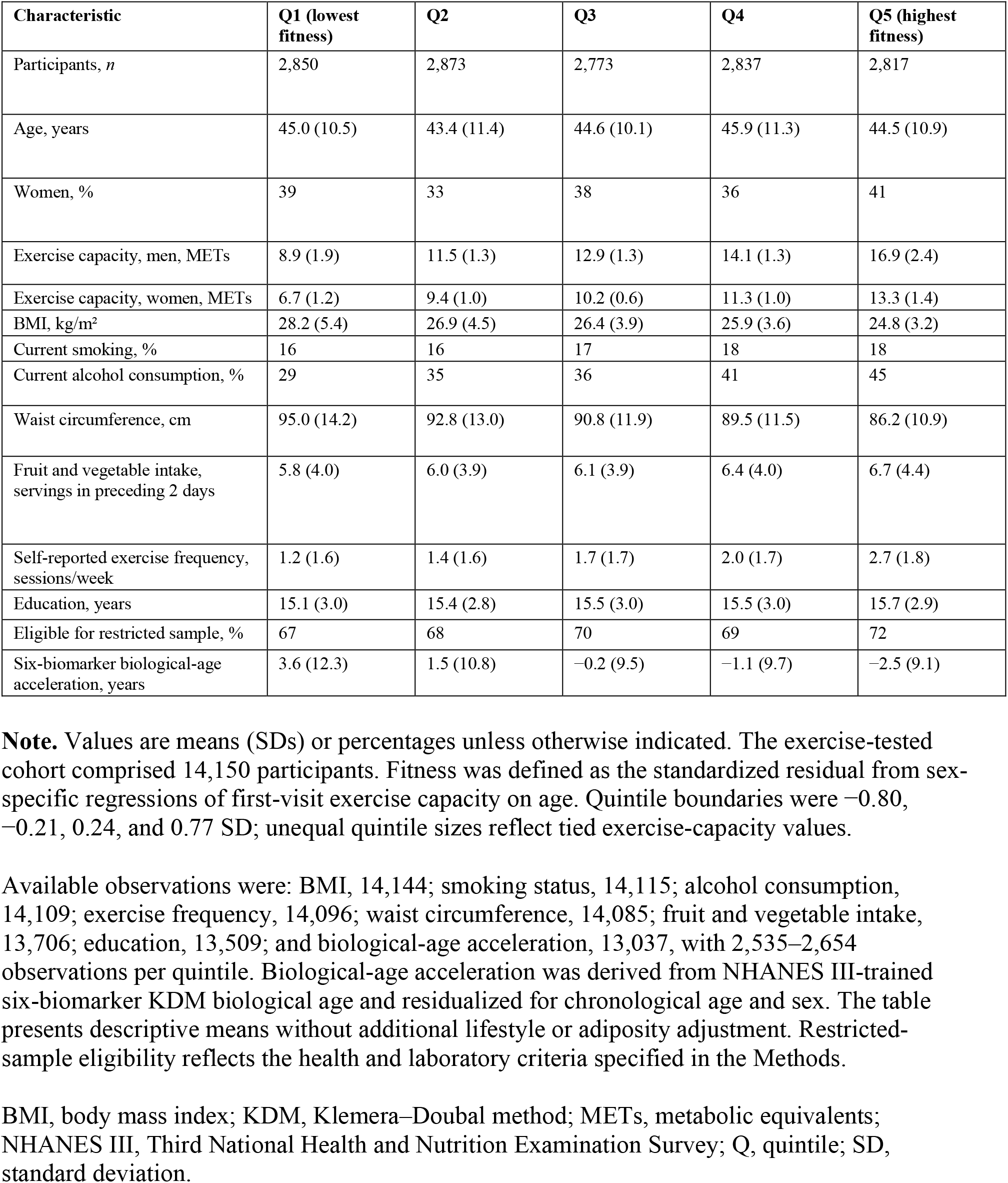
Baseline characteristics of the exercise-tested cohort by quintile of age- and sex-standardized fitness.

Six-biomarker KDM biological age correlated with chronological age at r = 0.68 in men and 0.67 in women; corresponding correlations for the nine-biomarker specification were 0.85 and 0.82. Mean six-biomarker biological age was 8.3 years below chronological age, with differences of 5.4 years in men and 13.3 years in women. The corresponding overall difference for the nine-biomarker specification was 3.7 years. Subsequent association analyses used residualized biological-age acceleration.

### 3.2. Cross-sectional associations with biological-age acceleration

Each SD higher fitness was associated with lower six-biomarker age acceleration across all four adjustment models. The coefficient was −2.12 years after adjustment for age, age squared, and sex (95% CI −2.31 to −1.93), −2.01 years after additional adjustment for smoking, alcohol consumption, and education (95% CI −2.20 to −1.82), and −1.30 years after adding BMI (95% CI −1.48 to −1.11). Additional adjustment for hypertension, diabetes, and cardiovascular disease yielded a coefficient of −1.21 years (95% CI −1.39 to −1.02; Table 2).

**Table 2.** Association of fitness with six-biomarker biological-age acceleration across sequential adjustment models.

| **Model** | **Adjustment variables added at each stage** | **Primary analytical sample (*n* = 12,415), β (95% CI)** | **Restricted sample (*n* = 9,070), β (95% CI)** |
|---|---|---|---|
| **Model 1** | Age, age squared, and sex | −2.12 (−2.31, −1.93) | −1.62 (−1.82, −1.43) |
| **Model 2** | Smoking status, alcohol consumption, and education | −2.01 (−2.20, −1.82) | −1.54 (−1.74, −1.35) |
| **Model 3, primary** | BMI | −1.30 (−1.48, −1.11) | −1.03 (−1.23, −0.83) |
| **Model 4** | Diagnosed hypertension, diabetes, and cardiovascular disease | −1.21 (−1.39, −1.02) | −1.03 (−1.23, −0.83) |

**Note.** Values are linear regression coefficients (95% CIs), expressed as years of biological-age acceleration per SD higher fitness. Each successive model includes all variables from the preceding model. Model 3 was the primary model. Confidence intervals were calculated using heteroskedasticity-consistent HC3 standard errors. All fitness associations had p < 0.001. The restricted sample met the health and laboratory criteria specified in the Methods.
BMI, body mass index; CVD, cardiovascular disease; SD, standard deviation.

In the primary model, the standardized association was −0.12 SD of age acceleration per SD of fitness. Adding fitness last to the covariate model increased R² by 0.0142, compared with 0.0656 when BMI was added last to the otherwise equivalent model in the same participants. Corresponding partial R² values were 0.0158 and 0.0691.

The association differed substantially between biological-age specifications. Among 12,185 participants with both measures and identical covariates and fitness scaling, the coefficient was −1.30 years for six-biomarker acceleration (95% CI −1.49 to −1.11; −0.12 SD) and −0.18 years for nine-biomarker acceleration (95% CI −0.29 to −0.06; −0.03 SD).

Adjusted six-biomarker acceleration decreased progressively across fitness quintiles. Relative to the lowest quintile, differences were −1.39 years in the second quintile (95% CI −1.99 to −0.79), −2.48 years in the third (95% CI −3.06 to −1.90), −2.87 years in the fourth (95% CI −3.46 to −2.27), and −3.47 years in the highest (95% CI −4.05 to −2.88; Table 3; Fig. 2a). The restricted cubic spline comparison provided no evidence of departure from linearity (likelihood-ratio p = 0.33).

**Fig. 2.**
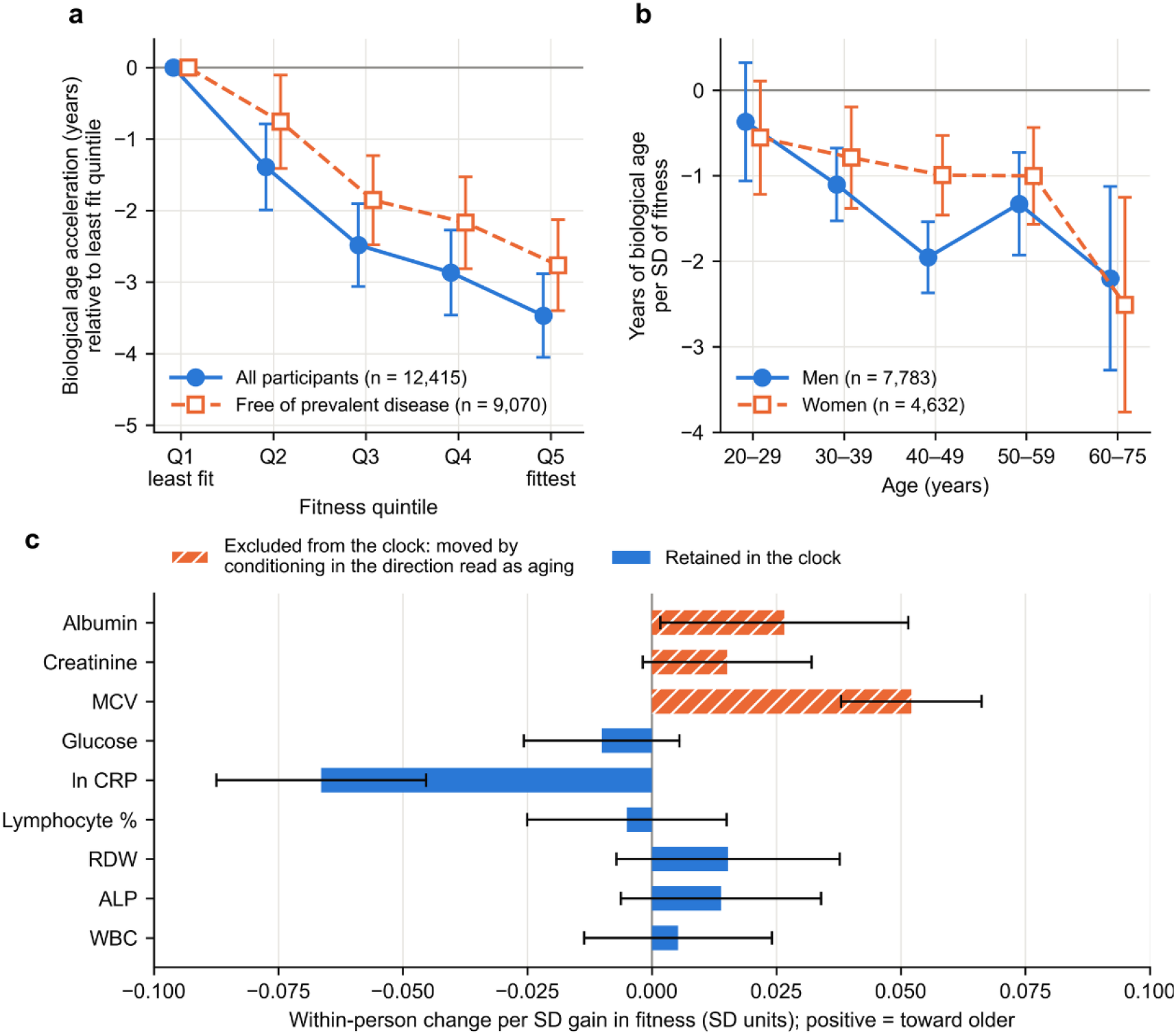
Cross-sectional and within-person associations of fitness with biological-age acceleration and individual biomarkers. **(a)** Adjusted differences in six-biomarker Klemera–Doubal method (KDM) biological-age acceleration across quintiles of age- and sex-standardized fitness in the primary analytical sample (n = 12,415) and restricted sample (n = 9,070). The lowest fitness quintile is the reference. Models adjusted for age, age squared, sex, smoking status, alcohol consumption, education, and body mass index (BMI). **(b)** Sex-specific associations between fitness and six biomarker biological-age accelerations within age categories. Estimates represent differences in acceleration (years) per SD increase in fitness. Models adjusted for age, age squared, smoking status, alcohol consumption, education, and BMI. **(c)** Within-person associations between fitness and the individual biomarkers included in the nine-biomarker KDM specification. Estimates are expressed in biomarker SD units per SD higher fitness and oriented according to each biomarker’s sex-specific age slope in the NHANES III training data. Positive estimates indicate associations in the older-age direction; negative estimates indicate associations in the younger-age direction. Hatched bars identify albumin, creatinine, and mean corpuscular volume, which were excluded from the primary six-biomarker specification. Biomarker-specific samples included 4,779–5,847 participants contributing 12,865–17,684 visits. Error bars represent 95% confidence intervals. ALP, alkaline phosphatase; CRP, C-reactive protein; MCV, mean corpuscular volume; NHANES III, Third National Health and Nutrition Examination Survey; RDW, red cell distribution width; SD, standard deviation; WBC, white blood cell count. CRP was log-transformed.

**Table 3.** Adjusted differences in six-biomarker biological-age acceleration across fitness quintiles.

| **Fitness quintile** | **Primary analytical sample, *n*** | **Adjusted difference, years (95% CI)** | **Restricted sample, *n*** | **Adjusted difference, years (95% CI)** |
|---|---|---|---|---|
| **Q1 (lowest fitness)** | 2,510 | Reference | 1,757 | Reference |
| **Q2** | 2,517 | −1.39 (−1.99, −0.79) | 1,834 | −0.76 (−1.41, −0.11) |
| **Q3** | 2,401 | −2.48 (−3.06, −1.90) | 1,779 | −1.85 (−2.48, −1.23) |
| **Q4** | 2,475 | −2.87 (−3.46, −2.27) | 1,810 | −2.17 (−2.81, −1.53) |
| **Q5 (highest fitness)** | 2,512 | −3.47 (−4.05, −2.88) | 1,890 | −2.76 (−3.40, −2.13) |
| **Nonlinearity, *p*** |  | 0.33 |  | 0.67 |

**Note.** Estimates are adjusted differences in biological-age acceleration relative to Q1. Models adjusted for age, age squared, sex, smoking status, alcohol consumption, education, and BMI. Confidence intervals were calculated using heteroskedasticity-consistent HC3 standard errors. The primary analytical and restricted samples included 12,415 and 9,070 participants, respectively.
Quintile boundaries were defined in the exercise-tested cohort and applied to both analytical samples. The nonlinearity p value derives from a separate likelihood-ratio comparison of a four-knot restricted cubic spline with a linear fitness term.
BMI, body mass index; CI, confidence interval; Q, quintile.

### 3.3. Longitudinal associations

The longitudinal sample included 5,010 participants contributing 13,026 observations. Of these participants, 2,834 had two eligible visits, 1,494 had three, 542 had four, and 140 had five or six. The median interval between the first and last tests was 4.1 years (IQR 2.2–6.2), and the median interval between consecutive tests was 2.1 years (IQR 1.3–3.8). Mean first-to-last change in fitness was −0.01 SD (SD 0.86). The correlation between the first two fitness measurements was 0.614. Compared with the 7,405 primary-sample participants without a qualifying repeat visit, these 5,010 participants had entered the databank 1.3 years earlier and were slightly older (45.4 vs 44.0 years), more often men (67% vs 60%), fitter (+0.21 SD), and had lower six-biomarker acceleration (−0.5 vs 0.8 years) and fewer prevalent diagnoses (18% vs 20%); all standardized differences were below 0.21 except calendar year (Online Resource 4). The cross-sectional fitness association did not differ between the two groups (−1.18 vs −1.31 years per SD; interaction p = 0.26).

Within-person changes in fitness were not clearly associated with changes in six-biomarker acceleration after adjustment for age and BMI (β = −0.106 years per SD of fitness; 95% CI −0.342 to 0.129; p = 0.38). In contrast, the nine-biomarker specification showed a positive within-person association (β = 0.207; 95% CI 0.058–0.355; p = 0.006; 4,937 participants and 12,769 observations). In that same sample, the six-biomarker coefficient was −0.099 years (95% CI −0.337 to 0.140; p = 0.42).

In the adjusted mixed-effects model, the baseline fitness-by-time coefficient for six-biomarker acceleration was 0.042 years per SD of fitness per year (95% CI −0.007 to 0.091; p = 0.092). The corresponding coefficient for nine-biomarker acceleration was 0.009 (95% CI −0.020 to 0.038; p = 0.55).

### 3.4. Variation by sex, age, and adiposity

Sex-stratified coefficients were −1.43 years per SD of fitness in men (95% CI −1.68 to −1.18) and −0.95 years in women (95% CI −1.22 to −0.67). In the fully interacted model allowing all covariate effects to differ by sex, the female-minus-male difference was 0.48 years per SD (95% CI 0.12–0.85; p = 0.010). In the pooled model constraining the remaining covariate effects to be equal, the fitness-by-sex coefficient was 0.24 years (95% CI −0.12 to 0.60; p = 0.19; Table 4).

**Table 4.** Associations of fitness with six-biomarker biological-age acceleration by sex, age, and BMI, with interaction tests.

| **Stratum or interaction** | **Primary sample, *n*** | **Primary sample, estimate (95% CI) or *p*** | **Restricted sample, *n*** | **Restricted sample, estimate (95% CI) or *p*** |
|---|---|---|---|---|
| **Sex** |  |  |  |  |
| Men | 7,783 | −1.43 (−1.68, −1.18) | 5,779 | −1.14 (−1.40, −0.88) |
| Women | 4,632 | −0.95 (−1.22, −0.67) | 3,291 | −0.72 (−1.02, −0.42) |
| Fitness × sex, pooled model, *p* |  | 0.19 |  | 0.20 |
| Fitness × sex, fully interacted model, *p* |  | 0.010 |  | 0.036 |
| **Age, years** |  |  |  |  |
| 20–29 | 1,228 | −0.41 (−0.90, 0.08) |  | NR |
| 30–39 | 2,721 | −1.00 (−1.35, −0.66) |  | NR |
| 40–49 | 4,097 | −1.63 (−1.94, −1.31) |  | NR |
| 50–59 | 3,372 | −1.24 (−1.66, −0.81) |  | NR |
| 60–75 | 997 | −2.18 (−3.01, −1.36) |  | NR |
| Fitness × age, per decade |  | −0.27 (−0.44, −0.10) |  | −0.16 (−0.34, 0.03) |
| Fitness × age, *p* |  | 0.002 |  | 0.10 |
| **BMI, kg/m<sup>2</sup>** |  |  |  |  |
| <25 | 4,947 | −1.06 (−1.32, −0.80) | 3,845 | −0.87 (−1.15, −0.58) |
| 25–29.9 | 5,215 | −1.31 (−1.60, −1.02) | 3,830 | −1.08 (−1.38, −0.78) |
| ≥30 | 2,253 | −2.85 (−3.47, −2.23) | 1,395 | −2.22 (−2.89, −1.54) |
| Fitness × obesity, ≥30 versus <30 kg/m<sup>2</sup> |  | −1.16 (−1.79, −0.54) |  | −0.84 (−1.55, −0.13) |
| Fitness × obesity, *p* |  | <0.001 |  | 0.020 |
| Fitness × three-category BMI, joint *p* |  | <0.001 |  | 0.028 |

**Note.** Stratum-specific estimates represent years of biological-age acceleration per SD higher fitness, with 95% CIs. Models adjusted for age, age squared, sex, smoking status, alcohol consumption, education, and BMI. Sex-stratified models omitted sex; BMI-stratified models omitted continuous BMI. Age-stratified models retained age and age squared within each category.
The pooled fitness-by-sex model constrained other covariate effects to be equal between sexes. The fully interacted model allowed all covariate effects to differ by sex. The fitness-by-age coefficient represents the change in the fitness association per additional decade of age. The fitness-by-obesity coefficient represents the difference in the fitness association between participants with BMI ≥30 and <30 kg/m<sup>2</sup>. Pooled interaction models retained all primary-model covariates, including continuous BMI. The joint interaction test across three BMI categories had 2 degrees of freedom. Interaction tests used the corresponding primary or restricted analytical sample; counts shown beside strata indicate stratum-specific sample sizes.
BMI, body mass index; CI, confidence interval; NR, not reported; SD, standard deviation.

The inverse association became stronger with increasing age in the continuous interaction model (fitness-by-age coefficient = −0.27 years per SD per decade; 95% CI −0.44 to −0.10; p = 0.002). Age-stratum estimates ranged from −0.41 years at ages 20–29 (95% CI −0.90 to 0.08) to −2.18 years at ages 60–75 (95% CI −3.01 to −1.36), although the progression across categories was not monotonic (Table 4; Fig. 2b).

In BMI-stratified models without continuous BMI adjustment, coefficients were −1.06 years among participants with BMI <25 kg/m² (95% CI −1.32 to −0.80), −1.31 years at BMI 25–29.9 kg/m² (95% CI −1.60 to −1.02), and −2.85 years at BMI ≥30 kg/m² (95% CI −3.47 to −2.23). Retaining continuous BMI within these strata yielded coefficients of −1.04, −1.24, and −2.20 years, respectively. In the pooled primary model retaining continuous BMI, the fitness-by-obesity coefficient was −1.16 years (95% CI −1.79 to −0.54; p < 0.001). The joint interaction test across the three BMI categories also yielded p < 0.001.

Among 12,362 participants with waist measurements, the lifestyle-adjusted coefficient was −2.01 years per SD. In the same participants, adding BMI attenuated its magnitude by 35.4% (bootstrap 95% CI 30.9%–39.7%), adding waist circumference by 39.0% (95% CI 34.5%–43.8%), and adding both by 41.6% (95% CI 36.8%–46.2%). After adjustment for both adiposity measures, the coefficient was −1.17 years (95% CI −1.36 to −0.99).

Among women, the fitness association did not clearly differ between those aged <50 and ≥50 years (interaction coefficient = −0.19 years per SD; 95% CI −0.78 to 0.39; p = 0.52).

### 3.5. Mortality associations

The six-biomarker mortality analysis included 17,453 participants and 87 deaths over 89,763 person-years, with a median follow-up of 5.5 years. Each SD higher six-biomarker acceleration was associated with higher all-cause mortality after adjustment for age and sex (HR = 1.34; 95% CI 1.14–1.58). The corresponding association for nine-biomarker acceleration was HR = 1.39 (95% CI 1.16–1.66), based on 17,077 participants, 83 deaths, and 87,573 person-years (Table 5). In the common sample with all six biological-age specifications available, comprising 17,029 participants and 82 deaths, the respective hazard-ratio point estimates were 1.35 and 1.41. The proportional-hazards test for the primary biological-age measure yielded p = 0.47.

**Table 5.**
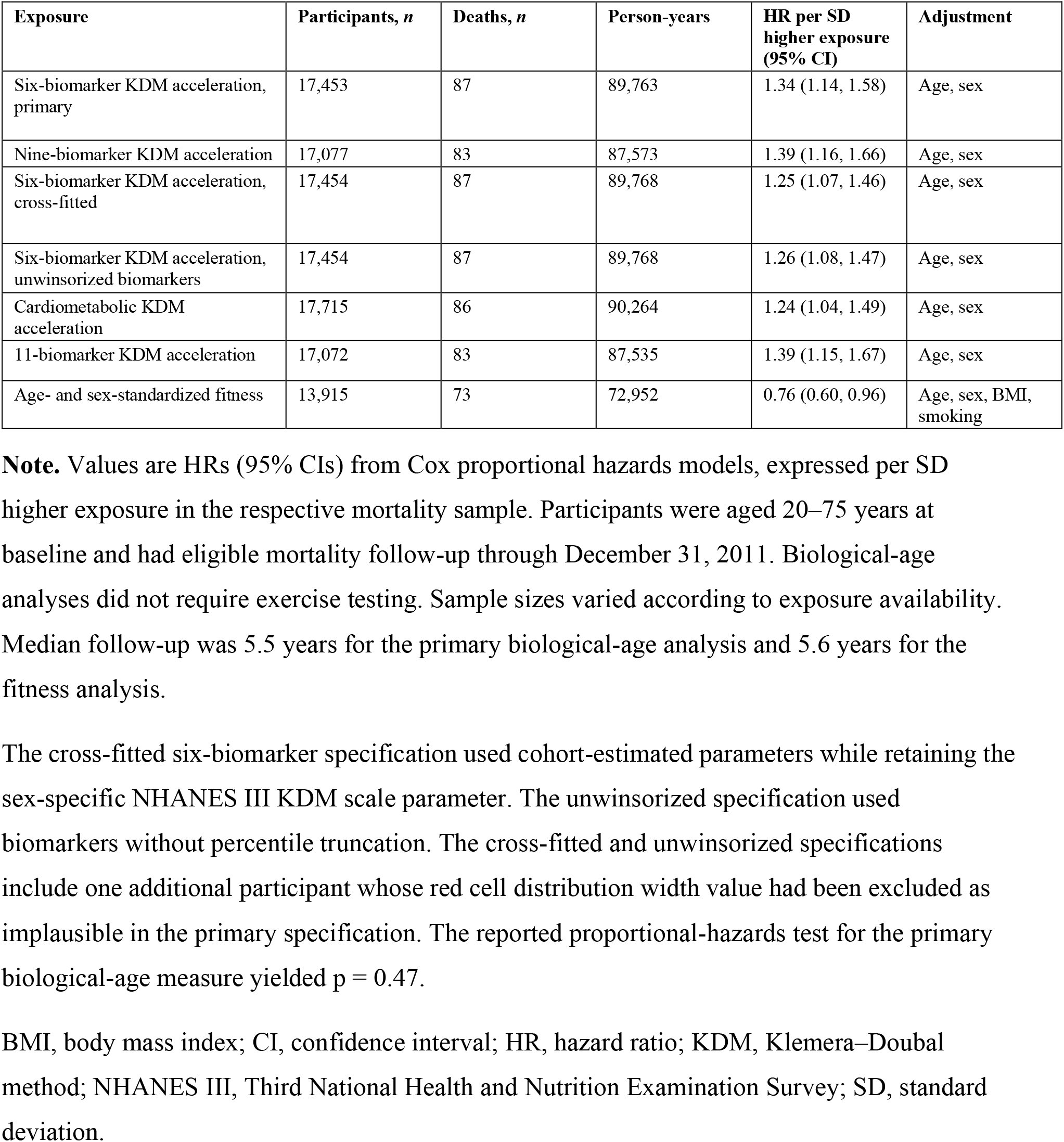
Associations of biological-age acceleration and fitness with all-cause mortality.

The fitness mortality analysis included 13,915 participants and 73 deaths over 72,952 person-years. Each SD higher fitness was associated with lower mortality after adjustment for age, sex, BMI, and smoking (HR = 0.76; 95% CI 0.60–0.96).

### 3.6. Sensitivity analyses

**Restricted sample.** Among 9,070 participants who met the specified health and laboratory criteria and had complete covariate data, the six-biomarker coefficient was −1.03 years per SD after BMI adjustment (95% CI −1.23 to −0.83). The corresponding nine-biomarker coefficient was −0.02 years (95% CI −0.14 to 0.10). For the six-biomarker specification, the highest-versus-lowest fitness quintile difference was −2.76 years (95% CI −3.40 to −2.13), with no evidence of nonlinearity (p = 0.67). The fitness-by-obesity interaction remained negative (β = −0.84; 95% CI −1.55 to −0.13; p = 0.020). The fully interacted sex comparison yielded p = 0.036, whereas the pooled fitness-by-sex term yielded p = 0.20. The age interaction was −0.16 years per SD per decade (95% CI −0.34 to 0.03; p = 0.10). Omitting the glucose restriction yielded a coefficient of −1.10 years (95% CI −1.31 to −0.90; n = 9,267); omitting both glucose and sodium restrictions yielded −1.11 years (95% CI −1.30 to −0.91; n = 10,015).

**Biomarker composition.** Marker-addition and removal analyses used estimated KDM specifications in a common sample of 12,186 participants. The estimated six-biomarker coefficient was −1.32 years per SD (95% CI −1.51 to −1.13). Adding albumin, creatinine, or mean corpuscular volume individually reduced the coefficients to −0.83 years (95% CI −0.99 to −0.66), −0.63 years (95% CI −0.77 to −0.49), and −0.79 years (95% CI −0.92 to −0.66), respectively. Adding pairs of these biomarkers yielded coefficients between −0.50 and −0.35 years. Removing retained biomarkers individually yielded standardized coefficients between −0.10 and −0.14 SD. Using hemoglobin-adjusted albumin in the relevant KDM specifications yielded association estimates consistent with the reported precision (Online Resource 2).

In the individual-biomarker longitudinal analyses, changes were signed relative to each biomarker’s sex-specific age association in the NHANES III training data. Higher fitness was associated with movement toward the older-age direction for albumin (β = 0.027 SD; 95% CI 0.002–0.051) and mean corpuscular volume (β = 0.052 SD; 95% CI 0.038–0.066). The creatinine estimate was 0.015 SD (95% CI −0.002 to 0.032). CRP changed in the younger-age direction (β = −0.066 SD; 95% CI −0.087 to −0.045); confidence intervals for the other retained biomarkers included zero (Fig. 2c).

**Alternative specifications and estimation procedures.** Cross-sectional associations remained inverse for the cross-fitted six-biomarker specification using the NHANES scale parameter (β = −1.49 years; 95% CI −1.75 to −1.23; −0.10 SD), cardiometabolic KDM (β = −1.40 years; 95% CI −1.62 to −1.18; −0.11 SD), and 11-biomarker KDM (β = −0.70 years; 95% CI −0.92 to −0.49; −0.06 SD). Unlike the primary six-biomarker measure, cardiometabolic KDM and 11-biomarker KDM showed inverse within-person associations: −1.75 years per SD (95% CI −2.07 to −1.43; 4,931 participants) and −0.92 years (95% CI −1.23 to −0.62; 4,930 participants), respectively. Both were associated with mortality (Table 5).

Using unwinsorized biomarkers yielded a primary-model coefficient of −1.38 years (95% CI −1.58 to −1.18). Additional winsorization of the outcome and continuous covariates yielded −1.28 years (95% CI −1.47 to −1.10), and Huber robust regression yielded −1.12 years (95% CI −1.28 to −0.95). Restriction to participants with all six biomarkers available yielded −1.30 years (95% CI −1.50 to −1.10; n = 11,242). Participants without a METs value (n = 5,220) were younger (43.2 vs 44.7 years), had a higher resting heart rate (74 vs 70 beats per minute) and 0.6 years higher six-biomarker acceleration, but similar BMI, smoking, education, and biomarker levels (Online Resource 4). Missingness varied mainly by calendar year (7–13% in 2003–2004 and 2011–2012; 34–37% in 2006–2010), and Little’s test rejected missing completely at random (p < 0.001). Weighting the primary model by the inverse probability of a valid test yielded −1.29 years (95% CI −1.48 to −1.10), and multiple imputation of missing covariates yielded −1.31 years (95% CI −1.48 to −1.13; n = 13,037). A clock retrained on NHANES III participants aged 20–75 years correlated 0.989 with the 30–75 clock and yielded a primary-model coefficient of −1.31 years (95% CI −1.50 to −1.12); the estimate among participants aged 20–29 years was −0.37 (95% CI −0.84 to 0.11), compared with −0.41 (95% CI −0.90 to 0.08) with the original clock.

**Additional covariates and exclusions.** Among 12,384 participants with exercise-frequency data, each additional weekly exercise session was associated with −0.45 years of acceleration after adjusting for primary-model covariates (95% CI −0.55 to −0.34). After adding fitness, the coefficient was −0.26 years (95% CI −0.38 to −0.15), a 41% attenuation. Conversely, adding exercise frequency attenuated the fitness coefficient by approximately 10%, from −1.29 years (95% CI −1.47 to −1.10) to −1.15 years (95% CI −1.35 to −0.96).

Further adjustment for alcohol quantity yielded a fitness coefficient of −1.29 years (95% CI −1.48 to −1.10). Adding fruit and vegetable intake yielded −1.23 years (95% CI −1.42 to −1.04), compared with −1.26 years in the same participants before dietary adjustment. Excluding users of lipid-lowering, glucose-lowering, or anti-inflammatory medications yielded −1.17 years (95% CI −1.37 to −0.98; n = 10,614). Excluding 627 participants with anemia yielded −1.19 years (95% CI −1.38 to −1.01), and excluding 700 participants with CRP ≥10 mg/L yielded −1.08 years (95% CI −1.26 to −0.91). Clustering standard errors by examination date yielded −1.30 years (95% CI −1.49 to −1.11; Online Resource 3).

**Exploratory bias analyses.** Dividing the primary coefficient by the first-to-second-test correlation of .614 yielded an illustrative measurement-error-adjusted estimate of −2.11 years per SD. Using the specified conversion from standardized differences to approximate risk ratios, the E-value was 2.09 for the highest-versus-lowest fitness quintile contrast and 1.93 for its confidence limit nearest the null. The corresponding E-value per SD of fitness was 1.50.

## 4. Discussion

In this occupational health-screening cohort, higher exercise-test-estimated fitness was associated with lower six-biomarker KDM biological-age acceleration after adjustment for demographic characteristics, lifestyle factors, and BMI. Each SD higher fitness corresponded to 1.30 years lower acceleration, and the highest fitness quintile differed from the lowest by 3.47 years. The association persisted after additional adjustment for waist circumference and in participants meeting the restricted health criteria. However, its magnitude depended substantially on biomarker composition: the corresponding nine-biomarker association was considerably smaller. Longitudinal findings also differed across specifications. Within-person fitness changes were not clearly associated with six-biomarker acceleration, were positively associated with nine-biomarker acceleration, and were inversely associated with cardiometabolic and 11-biomarker acceleration. These findings support an association between fitness and selected dimensions of blood-based physiological status while emphasizing that biological-age measures are not interchangeable indicators of aging.

### 4.1. Relationship to previous research

The inverse cross-sectional association is consistent with previous evidence linking exercise-test-estimated fitness to more favorable biological-age profiles. In NHANES, Shen et al. [10] examined 3,069 adults, including 1,429 women, and reported associations between treadmill-estimated fitness and phenotypic age. The present study extends this evidence through a larger analytical sample spanning ages 20–75 years, repeated exercise testing, comparisons across biomarker specifications, and mortality follow-up. Nevertheless, direct comparisons of effect sizes require caution because the NHANES study used clinical PhenoAge, whereas the present study used KDM. Even when the same biomarkers are included, different algorithms need not capture equivalent physiological variation [10].

The quintile estimates indicated progressively lower six-biomarker acceleration across increasing fitness levels. The spline analysis provided no evidence of departure from linearity in either the primary or restricted sample. These findings support a graded association across the observed fitness distribution, but a nonsignificant nonlinearity test does not establish strict linearity or rule out a plateau outside the observed range. Differences between this pattern and nonlinear associations reported for self-reported activity may reflect exposure measurement, population characteristics, adjustment strategies, or how biological age is constructed. The present analyses cannot determine which explanation accounts for differences between studies.

### 4.2. Biomarker composition and interpretation of biological age

Biomarker composition was central to the findings. In participants with both measures available, the six-biomarker association was −1.30 years per SD of fitness, compared with −0.18 years for the nine-biomarker specification. The contrast remained evident after standardizing the outcomes, indicating that differences in their numerical scales did not fully explain the discrepancy. Adding albumin, creatinine, or mean corpuscular volume individually attenuated the association, whereas removing individual retained biomarkers left standardized coefficients within a relatively narrow range. The six-biomarker association therefore did not depend entirely on any single retained component.

Physiological influences unrelated to aging provide a plausible explanation for some of this sensitivity. For example, in 170 healthy adults, Baxmann et al. [20] found that serum creatinine was associated with lean mass and was higher among participants reporting moderate or intense physical activity. Such findings illustrate how a biomarker can reflect physical characteristics relevant to fitness without exclusively representing age-related deterioration. Nevertheless, the present study did not directly measure the physiological processes responsible for the observed biomarker patterns. Muscle mass, plasma volume, erythrocyte turnover, and other potential explanations should therefore be treated as hypotheses rather than demonstrated mechanisms.

The individual-biomarker longitudinal findings partially support this interpretation. Within the study cohort, higher fitness was associated with albumin and mean corpuscular volume changes in the older-age direction, defined using sex-specific age slopes from the NHANES III training data. CRP changed in the younger-age direction, whereas the creatinine confidence interval included zero. These heterogeneous associations may contribute to differences between composite measures. However, the results do not show that conditioning caused the biomarker changes or that the excluded biomarkers are generally unsuitable for aging research.

A stronger association with fitness also does not establish that the six-biomarker specification measures aging more accurately. Excluding biomarkers changes the physiological construct represented by the composite and may better align it with the exposure under investigation. Although the exclusions preceded the fitness analyses, their validity requires replication beyond this cohort. More generally, Sluiskes et al. [4] demonstrated that cross-sectional biological-age methods rely on assumptions connecting biomarker associations with chronological age to otherwise unobserved differences in biological aging. Cross-sectional associations alone cannot establish these assumptions. The six- and nine-biomarker findings should consequently be interpreted as complementary evidence about different biomarker combinations, rather than as a comparison between a valid and an invalid clock.

### 4.3. Cross-sectional and longitudinal findings

The distinction between cross-sectional and longitudinal associations materially changes the study’s interpretation. Among 5,010 participants followed over a median of 4.1 years, the primary within-person coefficient was close to null (−0.106 years per SD of fitness; 95% CI −0.342 to 0.129). Baseline fitness was also not clearly associated with the subsequent trajectory of six-biomarker acceleration. These estimates do not support assuming that the cross-sectional difference of 1.30 years represents the change expected when an individual improves fitness.

Several explanations remain possible. Cross-sectional differences may reflect long-standing behavioral, constitutional, or health characteristics that do not change over a shorter observation period. Measurement variability may also obscure within-person associations, and the six-biomarker specification may be less responsive to changes occurring over the available follow-up. Conversely, shared determinants or reverse causation may account for part of the baseline association. The observational design cannot conclusively distinguish these explanations.

The alternative specifications demonstrate that the longitudinal finding was not uniformly null. The nine-biomarker association was positive, whereas cardiometabolic and 11-biomarker associations were inverse. The six-biomarker estimate remained inconclusive when restricted to the same participants as the nine-biomarker analysis, reducing the likelihood that sample composition alone explained that contrast. Collectively, these results indicate that fitness changes covary differently with the physiological components represented by different KDM specifications.

Intervention evidence also requires attention to the particular outcome and intervention. In the DO-HEALTH analysis, Bischoff-Ferrari et al. [21] reported small effects of omega-3 supplementation across several DNA methylation measures and an additive effect of omega-3, vitamin D, and exercise on DNAm PhenoAge. These findings neither isolate an effect of exercise alone nor validate the blood-based KDM specifications examined here. Future trials should measure changes in fitness alongside multiple biological-age outcomes and clinically relevant endpoints.

### 4.4. Adiposity and variation across participant groups

Adiposity accounted statistically for a substantial portion of the cross-sectional association. In the same participants, adjustment for BMI, waist circumference, or both attenuated the lifestyle-adjusted coefficient by approximately 35%–42%. The remaining association indicates that measured adiposity did not fully account for the findings. However, these percentages describe changes in conditional associations and do not estimate causal mediation. BMI and waist circumference cannot fully characterize fat distribution or lean mass, and we did not establish the temporal relationships among fitness, adiposity, and biomarker status.

The stronger association among participants with obesity persisted when we retained continuous BMI within strata and restricted the analysis by health and laboratory criteria. This pattern suggests that fitness may strongly distinguish physiological profiles among adults with obesity. Nevertheless, an observational interaction cannot show that improving fitness would yield a larger reduction in this group, and differences in body composition, metabolic health, or other unmeasured characteristics may explain it.

Evidence for age-related and sex-related variation was less consistent. In the continuous interaction model, the fitness association became more inverse with increasing age, but age-category estimates were not monotonic, and the interaction was attenuated in the restricted sample. The weaker association among participants aged 20–29 years was unchanged when the clock was retrained on NHANES III participants aged 20–75 years, so it is unlikely to reflect extrapolation beyond the training range; a narrower range of fitness and biomarker values among younger adults may contribute.

Associations were inverse in both men and women. The coefficient was more negative in men, but evidence for a sex difference depended on whether other covariate effects were allowed to vary by sex. This dependence should temper claims of a robust biological sex difference. The comparison between women aged <50 and ≥50 years did not identify clear effect modification, but age is an imprecise proxy for menopause. Evaluating hormonal explanations would require direct measures of reproductive status and more detailed physiological characterization.

### 4.5. Fitness and self-reported exercise

Fitness and self-reported exercise frequency retained inverse associations with six-biomarker acceleration after mutual adjustment. Adding fitness attenuated the exercise-frequency coefficient by approximately 41%, whereas adding exercise frequency attenuated the fitness coefficient by approximately 10%. This asymmetry suggests that fitness captured information about the biomarker profile beyond what weekly exercise frequency represented.

However, these results do not demonstrate that fitness replaces self-reported exercise or that measurement error explains the difference. Weekly session frequency provides limited information about exercise intensity, duration, and lifetime exposure, whereas test performance also reflects physiological capacity, body composition, health status, and other individual characteristics. The two measures represent related but distinct constructs. Their mutually adjusted associations therefore support complementary information rather than a causal pathway from reported exercise through fitness to biological age.

### 4.6. Mortality associations and clinical relevance

Higher six-biomarker acceleration was associated with mortality after adjustment for age and sex, supporting the measure’s prognostic relevance in this cohort. The nine-biomarker specification also predicted mortality despite its considerably smaller association with fitness. This combination is informative: a biological-age measure can capture mortality-related variation without being strongly associated with fitness.

The similar hazard ratios for six- and nine-biomarker acceleration should not be interpreted as demonstrating equivalent predictive performance. The analyses did not directly establish equivalence in discrimination, calibration, or incremental prediction, and the primary mortality analysis included only 87 deaths. Similarly, the lower mortality associated with higher fitness does not establish that biological-age acceleration mediates the fitness–mortality relationship.

The magnitude of the primary cross-sectional association was modest in standardized terms, approximately 0.12 SD of acceleration per SD of fitness. Fitness added 1.42 percentage points to explained variance when entered last into the primary model, compared with 6.56 percentage points for BMI. Thus, fitness identified one component of variation in the biological-age measure, rather than providing a comprehensive explanation. Differences expressed in biological-age years should not be interpreted as equivalent gains in lifespan or years of aging reversed.

### 4.7. Strengths and limitations

Strengths include the large sample, performance-based assessment of exercise capacity, inclusion of men and women across a broad adult age range, repeated measurements, and evaluation of mortality associations. Comparisons within common samples helped distinguish differences between biological-age specifications from differences in participant inclusion. The inverse cross-sectional association also persisted across several sensitivity analyses, including complete biomarker availability, alternative preprocessing, robust regression, and restriction by health status.

Several limitations remain. First, we estimated exercise capacity from stress-test performance rather than measuring it directly through respiratory gas analysis. Heart-rate-based stopping criteria and incomplete documentation of the test modality add uncertainty. The 0.614 correlation between repeated measurements reflects both measurement variability and genuine physiological change. Consequently, dividing the primary coefficient by this correlation provides only an illustrative sensitivity calculation, not a validated correction or an upper bound on the association.

Second, the cohort comprised adults attending occupational health examinations and may not represent the general population. Reasons for a missing exercise-capacity estimate were not recorded; missingness followed calendar period and was associated with higher resting heart rate, and participants with repeat visits were fitter and biologically younger at baseline than single-visit participants. Reweighting and imputation did not change the cross-sectional estimate, but the longitudinal analyses rest on a somewhat healthier subset. Analyses restricted to participants meeting specified health criteria reduced some sources of heterogeneity but could not exclude subclinical disease or reverse causation.

Third, biological-age construction introduces uncertainty. The six-biomarker specification was investigator-defined, and has not been validated outside this cohort. Mean biological age differed from chronological age, particularly among women, indicating that absolute values were not directly calibrated to chronological age in this cohort. Residualization addressed modeled age- and sex-related differences but did not establish transportability or validate the outcome as an individual rate of aging. The cross-fitted specification also retained the NHANES III scale parameter and therefore was not wholly independent of the external reference. Biomarkers were measured at a single examination, so transient conditions such as minor infections may have affected CRP and white blood cell count; the inverse association persisted after excluding participants with CRP ≥10 mg/L.

Fourth, residual confounding remains possible because diet, body composition, socioeconomic circumstances, and other determinants of fitness and biomarker status were incompletely measured. Current smoking was not lower among fitter participants (16% in the lowest and 18% in the highest quintile), which departs from the usual inverse association and may reflect self-report or characteristics of this screening population; smoking was adjusted for in Models 2–4. Examination-date clustering could not fully address employer-related dependence. The exploratory E-values depended on converting continuous-outcome differences to approximate risk ratios and should not be regarded as definitive evidence against unmeasured confounding.

Finally, limited follow-up and the number of deaths limited evaluation of long-term change and prognostic performance. Multiple subgroup and sensitivity analyses also warrant cautious interpretation, particularly where conclusions depended on model specification. External replication and intervention studies are needed to determine whether the observed associations generalize and whether changes in these measures track meaningful changes in health.

### 4.8. Conclusion

Higher exercise-test-estimated fitness was associated with lower six-biomarker KDM biological-age acceleration after adjustment for measured lifestyle factors and adiposity. However, the magnitude and longitudinal direction of the associations depended on biomarker composition. The primary measure predicted mortality but did not clearly track within-person fitness changes over the available follow-up. These findings support the relevance of fitness to selected blood-based physiological profiles while underscoring the need to distinguish cross-sectional biological-age differences, longitudinal responsiveness, and prognostic validity.

## Supporting information

Online Resource 1 - STROBE checklist

Online Resource 2 - Biomarker composition: marker addition and removal, and hemoglobin-adjusted albumin

Online Resource 3 - Additional covariates, exclusions, and alternative standard errors

Online Resource 4 - Data quality, repeat attendance, missing exercise-capacity data, and training age range

## Acknowledgments

We thank the staff of the Tel Aviv Medical Center Inflammation Survey for conducting the examinations and maintaining the databank on which this study is based.

## Statements and Declarations

### Ethics approval

The study was approved by the Tel Aviv Medical Center Helsinki Committee (approval numbers 0491-17 and 02-049).

### Informed consent

We obtained written informed consent from all participants.

### Data availability

The data underlying this study are not publicly available because of participant privacy and confidentiality restrictions. Requests for access may be directed to the corresponding author and will be considered subject to applicable institutional policies and ethical approvals.

### Use of generative AI

Generative artificial intelligence tools (Claude Fable 5.1, Anthropic) assisted with analysis code development and manuscript drafting, as described in the Methods. The authors reviewed and verified the generated content and retain full responsibility for the accuracy, integrity, and interpretation of the analyses and manuscript.

### Author contributions

Jonathan Rabinowitz: Conceptualization, Formal analysis, Validation, Writing – original draft. David Erez: Conceptualization (physiological and clinical interpretation), Validation, Writing – review and editing. Ohad Green: Validation, Writing – review and editing. Shawn Portal: Conceptualization (physiological and clinical interpretation), Validation, Writing – review and editing. Itzhak Shapira: Conceptualization, Validation, Writing – review. Ori Rogowski: Conceptualization, Validation, Writing – review. Sharon Toker: Conceptualization, Validation, Writing – review and editing.

