## Supplementary material for "Treadmill-estimated exercise capacity and blood-chemistry biological age in 12,415 working adults: the role of biomarker composition": Online Resource 1 - STROBE checklist

### STROBE Statement: checklist of items that should be included in reports of cohort studies

Manuscript: Treadmill-estimated exercise capacity and blood-chemistry biological age in 12,415 working adults: the role of biomarker composition (Rabinowitz, Erez, Green, Portal, Shapira, Rogowski, Toker). GeroScience. Corresponding author: Jonathan Rabinowitz, Wellness Research Lab, Bar-Ilan University, Ramat Gan, Israel; Jonathan.Rabinowitz@biu.ac.il

*Page numbers refer to the submission copy dated 29 November 2026 (41 pages, including tables and figures). The study combines cross-sectional, within-person (repeated-measures), and mortality analyses of one cohort; the cohort checklist is used and items are answered for each component where they differ.*

| Section/topic | Item | Recommendation | Page | Where and how reported |
|---|---|---|---|---|
| **Title and abstract** | 1 | (a) Indicate the study’s design with a commonly used term in the title or the abstract | 2 | Abstract, Methods: “This observational study included 12,415 adults … attending periodic health examinations”; within-person and registry-linked mortality analyses are named. The title names the exposure, outcome and cohort. |
| | | (b) Provide in the abstract an informative and balanced summary of what was done and what was found | 2 | Structured abstract (Background, Methods, Results, Conclusions) gives the primary estimate with 95% CI, the quintile contrast, the nine-biomarker contrast, the within-person null, and the mortality hazard ratio with the number of deaths. |
| **Introduction** | | | | |
| **Background/rationale** | 2 | Explain the scientific background and rationale for the investigation being reported | 3–4 | Introduction: biological-age measures and their dependence on biomarker composition; limits of self-reported activity; prior NHANES fitness study; need for longitudinal and mortality evidence. |
| **Objectives** | 3 | State specific objectives, including any prespecified hypotheses | 4 | Final Introduction paragraph: cross-sectional association using six- and nine-biomarker KDM; nonlinearity, adiposity, age and sex variation, exclusion of prevalent disease; within-person change; prognostic relevance via mortality. |
| **Methods** | | | | |
| **Study design** | 4 | Present key elements of study design early in the paper | 5 | Study design and participants: observational cohort drawn from periodic health examinations 2002–2013 with fasting blood tests, anthropometry, questionnaire and exercise stress test; cross-sectional, repeated-visit and registry-linked mortality components. |
| **Setting** | 5 | Describe the setting, locations, and relevant dates, including periods of recruitment, exposure, follow-up, and data collection | 5, 12 | Tel Aviv Medical Center Inflammation Survey, Tel Aviv Sourasky Medical Center, employer-sponsored screening, examinations 2002–2013 (p. 5); mortality linkage to the national death registry through 31 December 2011 (p. 12). |
| **Participants** | 6 | (a) Give the eligibility criteria, and the sources and methods of selection of participants. Describe methods of follow-up | 5, 11–12, 32 | Eligibility: aged 20–75 years at first examination; valid exercise-capacity estimate; sufficient biomarkers for six-biomarker KDM; complete covariates (p. 5; Fig. 1, p. 32). Longitudinal sample: two or more visits with fitness, KDM and BMI (p. 5, 11). Mortality follow-up from first examination to death or registry cut-off (p. 12). |
| | | (b) For matched studies, give matching criteria and number of exposed and unexposed | n/a | Not a matched study. |
| **Variables** | 7 | Clearly define all outcomes, exposures, predictors, potential confounders, and effect modifiers. Give diagnostic criteria, if applicable | 6–10 | Exposure: age- and sex-standardized exercise capacity (p. 6–7). Outcomes: KDM biological-age acceleration, six- and nine-biomarker specifications (p. 7–8); all-cause mortality (p. 12). Covariates: smoking, alcohol, education, BMI, waist, diagnoses (p. 8–9). Effect modifiers: sex, age, BMI/obesity (p. 10). |

| | | | | |
|---|---|---|---|---|
| **Data sources/measurement** | 8 | For each variable of interest, give sources of data and details of methods of assessment (measurement). Describe comparability of assessment methods if there is more than one group | 6–8 | Bruce-protocol treadmill test with cardiologist ECG review, Quinton Q-Stress system, heart-rate stopping rules, test-modality documentation (p. 6). KDM trained in NHANES III and implemented with the BioAge package; biomarker list; CRP high-sensitivity assay; laboratory methods referenced (p. 7–8). Questionnaire and physician-diagnosed conditions (p. 8–9). Death registry linkage (p. 12). |
| **Bias** | 9 | Describe any efforts to address potential sources of bias | 8, 11–14, 27–28 | Winsorization and implausible-value handling (p. 8); restricted sample excluding prevalent disease (p. 11); HC3 and examination-date-clustered standard errors, unwinsorized and robust-regression sensitivity analyses, inverse-probability weighting and multiple imputation for missing data, E-values and measurement-error calculation (p. 12–14); limitations on selection, confounding and reverse causation (p. 27–28). |
| **Study size** | 10 | Explain how the study size was arrived at | 5, 15 | All eligible databank participants were included; counts at each stage are reported (19,370 eligible; 14,150 exercise-tested; 13,037 with KDM; 12,415 complete; 5,010 longitudinal; 17,453 mortality), p. 5 and 15. No a priori power calculation; precision is conveyed by confidence intervals. |
| **Quantitative variables** | 11 | Explain how quantitative variables were handled in the analyses. If applicable, describe which groupings were chosen and why | 6–9 | Fitness as residual of METs on age within sex, in SD units, and in quintiles with stated boundaries (p. 6–7); acceleration as residual from a cubic age polynomial and sex (p. 8); age, age squared and BMI as continuous covariates; obesity cut-off at BMI ≥30 and age bands for interaction analyses (p. 9–10). |
| **Statistical methods** | 12 | (a) Describe all statistical methods, including those used to control for confounding | 9–12 | Sequential linear regression Models 1–4 with HC3 standard errors (p. 9); fixed-effects regression with person-clustered standard errors and linear mixed-effects models for within-person analyses (p. 11–12); Cox proportional hazards models adjusted for age and sex (fitness models also BMI and smoking) with proportional-hazards testing (p. 12). |
| | | (b) Describe any methods used to examine subgroups and interactions | 10 | Fitness-by-sex, fitness-by-age (continuous and age bands), fitness-by-obesity and BMI-category interactions; sex-stratified models; women aged <50 versus ≥50 (p. 10). |
| | | (c) Explain how missing data were addressed | 5, 13 | Complete-case primary analysis with counts of missing covariates; biological age computed with up to two missing biomarkers (p. 5, 8); comparison of participants with and without a METs value, Little’s MCAR test, inverse-probability weighting and multiple imputation (p. 13; Online Resource 4). |
| | | (d) If applicable, explain how loss to follow-up was addressed | 11–12 | Longitudinal analyses use all qualifying repeat visits with person-level fixed effects; mortality follow-up censored at the registry cut-off; repeat attenders compared with single-visit participants (p. 11–13, 17; Online Resource 4). |
| | | (e) Describe any sensitivity analyses | 12–14 | Biomarker addition and removal, hemoglobin-adjusted albumin, alternative KDM specifications (cross-fitted, 11-biomarker, cardiometabolic), unwinsorized biomarkers, additional winsorization, Huber regression, waist adjustment, alcohol quantity and diet, mutual adjustment with self-reported exercise, CRP ≥10 mg/L exclusion, E-values, measurement-error calculation, clock retrained on ages 20–75 (p. 12–14). |
| **Results** | | | | |
| **Participants** | 13 | (a) Report numbers of individuals at each stage of study, e.g., numbers potentially eligible, examined for eligibility, confirmed eligible, included in the study, completing follow-up, and analysed | 15, 32 | Results, Participants and baseline characteristics (p. 15) and Fig. 1 (p. 32). |
| | | (b) Give reasons for non-participation at each stage | 5, 20 | Reasons for a missing exercise test were not recorded (p. 5); participants |

| | | | | |
|---|---|---|---|---|
| | | | | without a METs value compared with those tested, and the calendar-year pattern of missingness described (p. 20; Online Resource 4). |
| | | (c) Consider use of a flow diagram | 32 | Fig. 1: participant flow for cross-sectional, longitudinal and mortality analyses. |
| **Descriptive data** | 14 | (a) Give characteristics of study participants (e.g., demographic, clinical, social) and information on exposures and potential confounders | 15, 34 | Results (p. 15) and Table 1 by fitness quintile (p. 34). |
| | | (b) Indicate number of participants with missing data for each variable of interest | 15, 34 | Available observations per variable in the Table 1 note; missing covariate counts in Methods (p. 5) and Online Resource 4. |
| | | (c) Summarise follow-up time (e.g., average and total amount) | 17, 19 | Longitudinal sample: visit counts, median interval between first and last tests 4.1 years, between consecutive tests 2.1 years (p. 17). Mortality: person-years and median follow-up 5.5 years (p. 19; Table 5). |
| **Outcome data** | 15 | Report numbers of outcome events or summary measures over time | 12, 19, 39 | Deaths by sample (97 eligible; 87 six-biomarker; 83 nine-biomarker; 73 fitness) p. 12 and 19; Table 5 (p. 39). Distribution of biological age and acceleration (p. 15). |
| **Main results** | 16 | (a) Give unadjusted estimates and, if applicable, confounder-adjusted estimates and their precision (e.g., 95% confidence interval). Make clear which confounders were adjusted for and why they were included | 16–19, 35–39 | Models 1–4 with 95% CIs and the variables added at each step (Table 2, p. 35; p. 16); quintile contrasts (Table 3); subgroup and interaction estimates (Table 4); hazard ratios (Table 5). Adjustment rationale in Methods (p. 9). |
| | | (b) Report category boundaries when continuous variables were categorized | 7, 36 | Quintile boundaries in SD units and METs ranges (p. 7; Table 1, Table 3); BMI categories and obesity cut-off (p. 10). |
| | | (c) If relevant, consider translating estimates of relative risk into absolute risk for a meaningful time period | n/a | Primary outcome is a continuous biological-age measure reported in years; mortality associations are reported as hazard ratios with event counts and person-years (Table 5). Absolute risk translation was not attempted given the small number of deaths. |
| **Other analyses** | 17 | Report other analyses done, e.g., analyses of subgroups and interactions, and sensitivity analyses | 17–21 | Longitudinal (p. 17), variation by sex, age and adiposity (p. 18), sensitivity analyses (p. 19–21), Online Resource 4 (data quality, repeat attendance, missing exercise data, training age range). |
| **Discussion** | | | | |
| **Key results** | 18 | Summarise key results with reference to study objectives | 22 | First Discussion paragraph. |
| **Limitations** | 19 | Discuss limitations of the study, taking into account sources of potential bias or imprecision. Discuss both direction and magnitude of any potential bias | 27–28 | Strengths and limitations: estimated rather than measured fitness and the test–retest correlation; occupational cohort, missing exercise data and repeat-attendance selection; biological-age construction and single-occasion biomarkers; residual confounding; limited follow-up and deaths. |
| **Interpretation** | 20 | Give a cautious overall interpretation of results considering objectives, limitations, multiplicity of analyses, results from similar studies, and other relevant evidence | 22–28 | Discussion sections on previous research, biomarker composition, cross-sectional versus longitudinal findings, adiposity, self-reported exercise, and mortality; prognostic relevance distinguished from responsiveness to fitness change. |
| **Generalisability** | 21 | Discuss the generalisability (external validity) of the study results | 28 | Second limitation paragraph: adults attending occupational health examinations may not represent the general population; missing-data and repeat-attendance selection characterised. |
| **Other information** | | | | |
| **Funding** | 22 | Give the source of funding and the role of the funders for the present study and, if applicable, for the original study on which the present article is based | 29 | Sources of Funding section (title page/back matter). |

*Checklist from von Elm E, Altman DG, Egger M, Pocock SJ, Gøtzsche PC, Vandenbroucke JP; STROBE Initiative. The Strengthening the Reporting of Observational Studies in Epidemiology (STROBE) statement: guidelines for reporting observational studies. PLoS Med. 2007;4:e296. https://doi.org/10.1371/journal.pmed.0040296*
