## Supplementary material for "Treadmill-estimated exercise capacity and blood-chemistry biological age in 12,415 working adults: the role of biomarker composition": Online Resource 2 - Biomarker composition: marker addition and removal, and hemoglobin-adjusted albumin

GeroScience. Corresponding author: Jonathan Rabinowitz, Wellness Research Lab, Bar-Ilan University, Ramat Gan, Israel; Jonathan.Rabinowitz@biu.ac.il


#### Contents


Table S2.1 Fitness association after adding albumin, creatinine, or mean corpuscular volume to the six-biomarker specification

Table S2.2 Fitness association after removing each retained biomarker from the six-biomarker specification

Table S2.3 Specifications using hemoglobin-adjusted albumin


Methods note. All specifications in this resource were re-estimated with the Klemera–Doubal method (KDM) in the BioAge R package, trained on nonpregnant NHANES III participants aged 30–75 years, so that specifications with different biomarker sets are compared like for like. Biological-age acceleration is the residual from regressing KDM biological age on a cubic polynomial of age and sex across all visits. Estimates are years of acceleration per SD higher age- and sex-standardized fitness from Model 3 (age, age squared, sex, smoking status, alcohol consumption, education, and BMI) with HC3 standard errors, in a common sample of 12,186 primary-sample participants with all nine biomarkers available. Standardized coefficients divide the coefficient by the SD of the respective acceleration measure in the common sample. Hemoglobin-adjusted albumin was obtained within each sex by regressing baseline albumin on hemoglobin and age and adjusting values to the sex-specific mean hemoglobin.

#### Table S2.1 Fitness association after adding albumin, creatinine, or mean corpuscular volume to the six-biomarker specification (n = 12,186)

| Specification | Years per SD (95% CI) | SD of acceleration | Standardized (SD per SD) |
| --- | --- | --- | --- |
| Six biomarkers, re-estimated | −1.32 (−1.51 to −1.13) | 10.38 | −0.13 (−0.15 to −0.11) |
| + albumin | −0.83 (−0.99 to −0.66) | 9.41 | −0.09 (−0.11 to −0.07) |
| + creatinine | −0.63 (−0.77 to −0.49) | 7.55 | −0.08 (−0.10 to −0.07) |
| + mean corpuscular volume | −0.79 (−0.92 to −0.66) | 7.21 | −0.11 (−0.13 to −0.09) |
| + albumin + creatinine | −0.35 (−0.49 to −0.22) | 7.28 | −0.05 (−0.07 to −0.03) |
| + albumin + mean corpuscular volume | −0.50 (−0.63 to −0.37) | 7.22 | −0.07 (−0.09 to −0.05) |
| + creatinine + mean corpuscular volume | −0.35 (−0.45 to −0.25) | 5.41 | −0.06 (−0.08 to −0.05) |
| Nine biomarkers, re-estimated | −0.18 (−0.28 to −0.07) | 5.72 | −0.03 (−0.05 to −0.01) |

Note. Each row is a separate KDM specification; all $p < 0.001$. The manuscript's primary estimate uses the original NHANES III-trained six-biomarker clock (−1.30 years per SD in the full primary sample); the re-estimated six-biomarker clock correlates 0.994 with it.

#### Table S2.2 Fitness association after removing each retained biomarker from the six-biomarker specification (n = 12,186)

| Specification | Years per SD (95% CI) | SD of acceleration | Standardized (SD per SD) |
| --- | --- | --- | --- |
| Six biomarkers, re-estimated | −1.32 (−1.51 to −1.13) | 10.38 | −0.13 (−0.15 to −0.11) |
| − glucose | −1.47 (−1.71 to −1.23) | 13.16 | −0.11 (−0.13 to −0.09) |
| − C-reactive protein | −0.75 (−0.89 to −0.61) | 7.88 | −0.10 (−0.11 to −0.08) |
| − lymphocyte percentage | −1.28 (−1.47 to −1.09) | 10.66 | −0.12 (−0.14 to −0.10) |
| − red cell distribution width | −1.76 (−1.98 to −1.54) | 12.18 | −0.14 (−0.16 to −0.13) |

| | | | |
|---|---|---|---|
| − alkaline phosphatase | −1.15 (−1.32 to −0.97) | 9.81 | −0.12 (−0.13 to −0.10) |
| − white blood cell count | −1.20 (−1.37 to −1.04) | 9.54 | −0.13 (−0.14 to −0.11) |

Note. Five-biomarker specifications; all $p < 0.001$. Standardized coefficients lie between −0.10 and −0.14 SD per SD, so no single retained biomarker drives the association.

### Table S2.3 Specifications using hemoglobin-adjusted albumin (n = 12,186)

| Specification | Years per SD (95% CI) | SD of acceleration | Standardized (SD per SD) |
|---|---|---|---|
| Six biomarkers + albumin | −0.83 (−0.99 to −0.66) | 9.41 | −0.09 (−0.11 to −0.07) |
| Six biomarkers + hemoglobin-adjusted albumin | −0.83 (−0.99 to −0.66) | 9.37 | −0.09 (−0.11 to −0.07) |
| Nine biomarkers | −0.18 (−0.28 to −0.07) | 5.72 | −0.03 (−0.05 to −0.01) |
| Nine biomarkers with hemoglobin-adjusted albumin | −0.18 (−0.28 to −0.07) | 5.73 | −0.03 (−0.05 to −0.01) |

Note. Within-sex regression of albumin on hemoglobin and age explained little of the variance in albumin, and adjusting albumin to the sex-specific mean hemoglobin left the estimates unchanged to the reported precision. In the primary sample, hemoglobin itself was unrelated to fitness after adjustment for age and sex (0.00 SD per SD; 95% CI −0.01 to 0.01), whereas albumin was weakly lower with higher fitness (−0.04 SD per SD; 95% CI −0.06 to −0.03) with or without hemoglobin adjustment.
