## Supplementary material for "Treadmill-estimated exercise capacity and blood-chemistry biological age in 12,415 working adults: the role of biomarker composition": Online Resource 3 - Additional covariates, exclusions, and alternative standard errors

GeroScience. Corresponding author: Jonathan Rabinowitz, Wellness Research Lab, Bar-Ilan University, Ramat Gan, Israel; Jonathan.Rabinowitz@biu.ac.il


#### Contents


Table S3.1 Fitness association after additional covariate adjustment and after exclusions, with the same-sample Model 3 estimate for comparison

Table S3.2 Alternative restricted-sample definitions

Table S3.3 Standard errors clustered by examination date, and further interaction tests among women


Methods note. Estimates are years of six-biomarker KDM biological-age acceleration (original NHANES III-trained clock) per SD higher age- and sex-standardized fitness from Model 3 (age, age squared, sex, smoking status, alcohol consumption, education, and BMI) with HC3 standard errors, unless stated. Because each additional covariate or exclusion changes the analytic sample, the Model 3 estimate re-fitted in exactly the same participants is shown alongside each result so that the effect of the adjustment can be separated from the effect of the sample. Alcohol quantity is log(1 + drinks per week); diet is fruit plus vegetable servings per day. Anemia was defined from hemoglobin by sex; CRP ≥ 10 mg/L identifies possible acute inflammation. Medication exclusions use self-reported use of lipid-lowering, glucose-lowering (including insulin), and anti-inflammatory (NSAID, steroid, or other anti-inflammatory) drugs.

#### Table S3.1 Fitness association after additional covariate adjustment and after exclusions

| Analysis | n | Fitness coefficient, years per SD (95% CI) | Model 3 in the same participants |
|---|---|---|---|
| Primary Model 3 | 12,415 | −1.30 (−1.48 to −1.11) | — |
| + alcohol quantity, log(1 + drinks/week) | 12,172 | −1.29 (−1.48 to −1.10) | −1.29 |
| + fruit and vegetable servings | 12,190 | −1.23 (−1.42 to −1.04) | −1.26 |
| + hemoglobin | 12,415 | −1.29 (−1.47 to −1.10) | −1.30 |
| Excluding lipid-lowering medication users | 10,966 | −1.28 (−1.48 to −1.09) | −1.28 |
| Excluding glucose-lowering medication users | 12,130 | −1.20 (−1.38 to −1.01) | −1.20 |
| Excluding anti-inflammatory medication users | 12,121 | −1.27 (−1.46 to −1.08) | −1.27 |
| Excluding users of any of these medications | 10,614 | −1.17 (−1.37 to −0.98) | −1.17 |
| Excluding participants with anemia (n = 627) | 11,788 | −1.19 (−1.38 to −1.01) | −1.19 |
| Excluding participants with CRP ≥ 10 mg/L (n = 700) | 11,715 | −1.08 (−1.26 to −0.91) | −1.08 |

Note. All $p < 0.001$. Where the fitness coefficient equals the same-sample Model 3 estimate, the additional covariate contributed nothing beyond the change in sample; the dietary adjustment moved the estimate by 0.03 years.

#### Table S3.2 Alternative restricted-sample definitions

| Restricted sample | n | Fitness coefficient, years per SD (95% CI) |
|---|---|---|
| Manuscript definition: no prevalent diagnosis, fasting glucose 70–125 mg/dL, sodium 135–145 mmol/L | 9,070 | −1.03 (−1.23 to −0.83) |
| No prevalent diagnosis and sodium criterion, without the glucose criterion | 9,267 | −1.10 (−1.31 to −0.90) |
| No prevalent diagnosis or diabetes medication only, without laboratory criteria | 10,015 | −1.11 (−1.30 to −0.91) |

Note. Prevalent diagnoses are cardiovascular disease, stroke, diabetes (diagnosis or medication), cancer, neurological disease, rheumatic disease, peripheral vascular or occlusive disease, chronic fatigue, and a mental health diagnosis. All $p < 0.001$.

### Table S3.3 Standard errors clustered by examination date, and further interaction tests among women

| Analysis | n | Estimate (95% CI) | p |
| --- | --- | --- | --- |
| Primary Model 3 with standard errors clustered by examination date (2,045 clusters, median size 6) | 12,415 | −1.30 (−1.49 to −1.11) | < 0.001 |
| Primary Model 3, HC3 standard errors (for comparison) | 12,415 | −1.30 (−1.48 to −1.11) | < 0.001 |
| Women: fitness × age ≥ 50 years interaction (Model 3 without sex) | 4,632 | −0.19 (−0.78 to 0.39) | 0.52 |
| Women: fitness × current hormone therapy interaction (414 users) | 4,632 | −0.10 (−0.98 to 0.78) | 0.82 |

Note. Participants examined on the same date may share employer, season, and laboratory batch; clustering by examination date widened the confidence interval by 0.01 years at each end. Age ≥ 50 years is used as an imperfect proxy for menopausal status.
