## Supplementary material for "Treadmill-estimated exercise capacity and blood-chemistry biological age in 12,415 working adults: the role of biomarker composition": Online Resource 4 - Data quality, repeat attendance, missing exercise-capacity data, and training age range

### Data quality, repeat attendance, missing exercise-capacity data, and training age range: additional analyses

GeroScience. Corresponding author: Jonathan Rabinowitz, Wellness Research Lab, Bar-Ilan University, Ramat Gan, Israel; Jonathan.Rabinowitz@biu.ac.il


#### Contents


Table S4.1 Implausible laboratory values and winsorization, by biomarker

Table S4.2 Longitudinal-sample participants compared with single-visit participants, and the fitness association by repeat status

Table S4.3 Participants with and without a valid exercise-capacity estimate

Table S4.4 Missing exercise-capacity data: pattern by calendar year, Little's test, inverse-probability weighting, and multiple imputation

Table S4.5 Six-biomarker KDM trained on NHANES III ages 20–75 compared with 30–75


Methods note. All analyses used the samples defined in the main text: first visits of participants aged 20–75 years (n = 19,370), the exercise-tested cohort (n = 14,150), the primary analytical sample (n = 12,415), the restricted sample (n = 9,070), and the longitudinal sample (5,010 participants, 13,026 observations). Regression models follow Model 3 of the main text (age, age squared, sex, smoking status, alcohol consumption, education, and BMI) with HC3 standard errors unless stated. Standardized mean differences (SMD) are the difference in means divided by the pooled SD; for binary variables the SD is derived from the proportions. Implausible-value and winsorization counts were obtained by comparing the raw databank values with the biomarker file used to calculate biological age. Little's test used the expectation–maximization estimate of the multivariate normal mean and covariance (Little, 1988). Inverse-probability weights were the stabilized inverse of the fitted probability of having a valid METs value from a logistic model with a natural spline of age (4 df), sex, six-biomarker acceleration, BMI and BMI squared, smoking, alcohol, education, hypertension, diabetes, cardiovascular disease, any prevalent diagnosis, and calendar year, fitted among first visits with a biological-age estimate and complete covariates (n = 16,767). Multiple imputation used the mice package (20 imputations, 10 iterations; predictive mean matching for continuous variables, logistic and polytomous regression for alcohol and smoking) with waist circumference, resting heart rate, exercise frequency, prevalent diagnosis, and calendar year as auxiliary variables; estimates were pooled by Rubin's rules. The 20–75 clock was trained with the BioAge package on nonpregnant NHANES III participants aged 20–75 years (n = 13,228) using the same six winsorized biomarkers and applied to the cohort; acceleration was residualized on a cubic polynomial of age and sex across all visits as in the main text.

#### Table S4.1 Implausible laboratory values and winsorization, by biomarker (all visits of participants aged 20–75 years matched to the biological-age input file, n = 34,988 visits)

| Biomarker | Values, n | Set to missing, n | Values set to missing | Retained range | Winsorization limits, 0.5th / 99.5th percentile | Values replaced, low / high | % replaced |
|---|---|---|---|---|---|---|---|
| Glucose (mg/dL) | 33,075 | 1 | 38 | 41–399 | 66.00 / 183.00 | 152 / 158 | 0.94 |
| CRP (mg/L) | 34,743 | 0 | — | 0–159.77 | 0.15 / 26.07 | 259 / 158 | 1.20 |
| Lymphocytes (%) | 32,518 | 2 | 0.0, 1.8 | 2.14–87.9 | 13.40 / 50.68 | 153 / 164 | 0.97 |
| RDW (%) | 32,527 | 5 | 0.0, 5.8, 25.1, 25.8, 27.3 | 10.4–24.5 | 11.40 / 17.10 | 150 / 157 | 0.94 |
| ALP (U/L) | 31,540 | 1 | -1 | 10–315 | 27.00 / 128.76 | 126 / 158 | 0.90 |

| | | | | | | | |
|---|---|---|---|---|---|---|---|
| WBC (10^9/L) | 32,528 | 5 | 0.0, 31.1, 43.4, 54.4, 62.8 | 1.7–25.5 | 3.50 / 12.80 | 153 / 154 | 0.94 |
| Creatinine (mg/dL) | 32,871 | 5 | 5.06, 5.30, 5.79, 7.29, 9.91 | 0.58–4.36 | 0.73 / 1.52 | 135 / 151 | 0.87 |
| Albumin (g/dL) | 32,872 | 3 | 0.42, 0.44, 7.80 | 2.7–5.9 | 3.90 / 5.20 | 140 / 84 | 0.68 |
| MCV (fL) | 32,528 | 11 | 0.0, 30.4, 39.4, 52.0, 55.3, 57.6, 58.7, 58.9, 59.1, 59.8, 122.6 | 60–120 | 69.90 / 98.60 | 163 / 158 | 0.99 |

Note. In total, 33 of 295,202 values (0.011%) were set to missing and 2,773 (0.94%) were replaced by winsorization. Percentile limits were computed by the original pipeline over all visits in the databank (ages 18–93). The values set to missing imply the following cut-offs: glucose < 40 mg/dL; lymphocytes < 2%; RDW < 10% or > 25%; ALP ≤ 0 U/L; WBC ≤ 0 or > $30 \times 10^9$/L; creatinine > 5 mg/dL; albumin < 1 or > 6 g/dL; MCV < 60 or > 120 fL; no CRP value was set to missing. In the primary analytical sample (first visits, n = 12,415), no participant had any of the six primary biomarkers set to missing and 651 (5.2%) had at least one primary biomarker winsorized. The upper-tail values pulled in were clinically extreme rather than erroneous (for example, glucose median 235 mg/dL, maximum 399, limit 183; CRP median 33 mg/L, maximum 160, limit 26). ALP, alkaline phosphatase; CRP, C-reactive protein; MCV, mean corpuscular volume; RDW, red cell distribution width; WBC, white blood cell count.

### Table S4.2 Longitudinal-sample participants compared with single-visit participants in the primary analytical sample (first-visit values), and the fitness association by repeat status

| Characteristic | Longitudinal sample (n = 5,010) | Single visit (n = 7,405) | SMD | p |
|---|---|---|---|---|
| Age (years) | 45.43 (10.12) | 44.03 (11.28) | 0.13 | < 0.001 |
| Women | 32.6% | 40.5% | -0.16 | < 0.001 |
| Year of first visit | 2005.42 (2.28) | 2006.75 (2.70) | -0.53 | < 0.001 |
| Exercise capacity (METs) | 12.22 (3.23) | 11.60 (3.13) | 0.20 | < 0.001 |
| Fitness (age- and sex-standardized SD) | 0.13 (1.03) | -0.08 (0.99) | 0.21 | < 0.001 |
| Six-biomarker acceleration (years) | -0.54 (10.13) | 0.78 (10.74) | -0.13 | < 0.001 |
| Nine-biomarker acceleration (years) | -0.33 (5.96) | 0.26 (6.34) | -0.10 | < 0.001 |
| BMI ($kg/m^2$) | 26.47 (4.13) | 26.48 (4.50) | -0.00 | 0.880 |
| Waist (cm) | 91.38 (12.41) | 90.71 (12.87) | 0.05 | 0.004 |
| Resting heart rate (beats/min) | 69.17 (11.52) | 70.05 (11.81) | -0.07 | < 0.001 |
| Current smoker | 15.6% | 17.8% | -0.06 | 0.002 |
| Any alcohol | 40.4% | 35.5% | 0.10 | < 0.001 |
| Education (years) | 15.76 (2.88) | 15.29 (2.98) | 0.16 | < 0.001 |
| Self-reported exercise sessions per week | 1.92 (1.80) | 1.75 (1.75) | 0.10 | < 0.001 |
| Hypertension diagnosis | 11.7% | 12.2% | -0.02 | 0.387 |
| Diabetes diagnosis | 2.6% | 4.1% | -0.08 | < 0.001 |
| Cardiovascular disease diagnosis | 2.5% | 3.6% | -0.07 | < 0.001 |
| Any prevalent diagnosis | 17.8% | 20.4% | -0.07 | < 0.001 |
| Meets restricted-sample criteria | 74.1% | 72.3% | 0.04 | 0.031 |
| CRP ≥ 10 mg/L | 4.6% | 6.3% | -0.08 | < 0.001 |

Note. Mean (SD) or percentage. The longitudinal sample comprises participants with two or more visits with a valid METs value, six-biomarker biological age, and BMI; of the 7,405 others, 3,569 had further databank visits without a qualifying repeat measurement and 3,836 attended once. SMD, standardized mean difference (longitudinal minus single visit); p from t-test or chi-square test; n with data varies slightly for waist circumference, heart rate, exercise frequency, nine-biomarker acceleration and CRP. In a logistic model, membership of the longitudinal sample was associated with earlier calendar year of entry (OR 0.81 per year), male sex (OR 0.67 for women), higher fitness (OR 1.17 per SD), more education (OR 1.06 per year), and absence of a prevalent diagnosis (OR 0.84).

### Table S4.2 (continued) Fitness association (Model 3) by repeat status

| Sample and outcome | Longitudinal-sample participants | Single-visit participants | Interaction: fitness × longitudinal-sample membership |
|---|---|---|---|
| Primary sample, six-biomarker acceleration | −1.18 (−1.45 to −0.91); n = 5,010 | −1.31 (−1.57 to −1.06); n = 7,405 | 0.21 (−0.15 to 0.57); p = 0.26 |
| additionally adjusted for calendar year | | | 0.21 (−0.15 to 0.57); p = 0.26 |
| Restricted sample, six-biomarker acceleration | −1.02 (−1.31 to −0.73); n = 3,713 | −1.00 (−1.27 to −0.72); n = 5,357 | −0.02 (−0.41 to 0.37); p = 0.92 |

| | | | |
|---|---|---|---|
| Primary sample, nine-biomarker acceleration | −0.06 (−0.22 to 0.11); n = 4,930 | −0.23 (−0.38 to −0.07); n = 7,255 | 0.18 (−0.04 to 0.40); p = 0.12 |
| Primary sample, Q5 vs Q1, six-biomarker acceleration | −3.10 (−4.00 to −2.21) | −3.45 (−4.23 to −2.67) | — |

Note. Values are years of biological-age acceleration per SD higher fitness (95% CI) from Model 3 (age, age squared, sex, smoking, alcohol, education, BMI; HC3 standard errors) fitted separately in each group; the interaction term comes from the pooled model. Q, quintile of fitness defined in the exercise-tested cohort.

### Table S4.3 Participants with and without a valid exercise-capacity estimate at the first visit (participants aged 20–75 years, n = 19,370)

| Characteristic | Valid METs value (n = 14,150) | No METs value (n = 5,220) | SMD | p |
|---|---|---|---|---|
| Age (years) | 44.67 (10.86) | 43.17 (10.88) | 0.14 | < 0.001 |
| Women | 37.3% | 35.0% | 0.05 | 0.004 |
| Year of first visit | 2006.35 (2.60) | 2006.93 (2.17) | -0.24 | < 0.001 |
| BMI ($kg/m^2$) | 26.46 (4.36) | 26.07 (4.12) | 0.09 | < 0.001 |
| Waist (cm) | 90.88 (12.71) | 90.05 (12.44) | 0.07 | < 0.001 |
| Resting heart rate (beats/min) | 69.60 (11.59) | 74.30 (12.37) | -0.39 | < 0.001 |
| Current smoker | 16.7% | 16.1% | 0.01 | 0.380 |
| Any alcohol | 37.2% | 38.8% | -0.03 | 0.046 |
| Education (years) | 15.45 (2.94) | 15.35 (2.81) | 0.04 | 0.029 |
| Self-reported exercise sessions per week | 1.81 (1.77) | 1.70 (1.72) | 0.06 | < 0.001 |
| Glucose (mg/dL) | 92.84 (18.56) | 91.91 (16.42) | 0.05 | 0.001 |
| CRP (mg/L) | 2.89 (4.90) | 2.82 (5.13) | 0.02 | 0.348 |
| Lymphocytes (%) | 30.32 (6.93) | 30.08 (7.03) | 0.03 | 0.051 |
| RDW (%) | 13.10 (0.90) | 13.11 (0.99) | -0.01 | 0.589 |
| ALP (U/L) | 60.47 (18.15) | 62.66 (19.11) | -0.12 | < 0.001 |
| WBC ($\times 10^9$/L) | 6.83 (1.74) | 6.87 (1.81) | -0.02 | 0.271 |
| Creatinine (mg/dL) | 1.07 (0.17) | 1.06 (0.15) | 0.03 | 0.090 |
| Albumin (g/dL) | 4.52 (0.24) | 4.53 (0.27) | -0.03 | 0.137 |
| MCV (fL) | 87.50 (4.58) | 87.45 (4.63) | 0.01 | 0.598 |
| Six-biomarker KDM biological age (years) | 36.34 (14.70) | 35.70 (15.00) | 0.04 | 0.012 |
| Six-biomarker acceleration (years) | 0.26 (10.55) | 0.85 (10.71) | -0.06 | 0.001 |
| Nine-biomarker acceleration (years) | 0.03 (6.21) | 0.30 (6.44) | -0.04 | 0.015 |
| Hypertension diagnosis | 12.3% | 10.5% | 0.06 | < 0.001 |
| Diabetes diagnosis | 3.6% | 3.2% | 0.02 | 0.173 |
| Cardiovascular disease diagnosis | 3.2% | 2.7% | 0.03 | 0.043 |
| Any prevalent diagnosis | 19.7% | 18.1% | 0.04 | 0.017 |
| Meets restricted-sample criteria | 69.2% | 67.1% | 0.05 | 0.005 |
| CRP ≥ 10 mg/L | 5.7% | 5.3% | 0.02 | 0.335 |

Note. Mean (SD) or percentage; biomarkers and biological age were available for about 4,600 of the 5,220 participants without a METs value (six-biomarker biological age for 4,583), resting heart rate for 4,721 (90%). SMD, standardized mean difference (valid minus missing). The test-modality field was coded for 5,209 of those without a value, so a test was generally scheduled; the databank does not record why no METs value was obtained. The proportion without a value was 32% at ages 20–29, 29% at 30–39, 27% at 40–49, 24% at 50–59, and 22% at 60–75.

### Table S4.4a Proportion of first visits without a valid METs value, by calendar year

| Year | 2002 | 2003 | 2004 | 2005 | 2006 | 2007 | 2008 | 2009 | 2010 | 2011 | 2012 | 2013–2015 |
|---|---|---|---|---|---|---|---|---|---|---|---|---|
| First visits, n | 348 | 2,221 | 2,340 | 2,695 | 2,583 | 2,313 | 2,277 | 1,547 | 1,774 | 1,064 | 166 | 42 |
| Without METs value, % | 49 | 7 | 13 | 27 | 34 | 37 | 36 | 35 | 35 | 13 | 5 | 12 |

Note. Participants aged 20–75 years at their first visit. In a logistic model among first visits with a biological-age estimate and complete covariates (n = 16,767), a valid METs value was less likely with later calendar year (OR 0.91 per year), higher six-biomarker acceleration (OR 0.994 per year of acceleration), and alcohol use (OR 0.89), and more likely with older age (OR 1.07 per decade), higher BMI (OR 1.02 per $kg/m^2$), and more education (OR 1.02 per year); sex, smoking, hypertension, diabetes, and cardiovascular disease were not clearly associated.

### Table S4.4b Little's test of missing completely at random

| Variable set | n | Missingness patterns | $\chi^2$ | df | p |
|---|---|---|---|---|---|
| First visits: age, sex, METs, six-biomarker acceleration, BMI, current smoking, alcohol, education, resting heart rate, waist circumference | 19,370 | 47 | 1,395.7 | 335 | < 0.001 |
| First visits: primary-model variables only (age, sex, METs, acceleration, BMI, current smoking, alcohol, education) | 19,370 | 25 | 367.2 | 137 | < 0.001 |
| Exercise-tested participants with biological age: primary-model covariates (622 of 13,037 incomplete) | 13,037 | 9 | 97.1 | 51 | < 0.001 |

Note. The test rejects missing completely at random in each set, indicating that missingness is related to observed variables (calendar year, age, resting heart rate, acceleration); it cannot distinguish missing at random from missing not at random. Among the 13,037 exercise-tested participants with biological age, covariates were missing for smoking (35), alcohol (41), education (581), and BMI (6); these 622 participants were older (46.3 vs 44.6 years), entered later (2007.1 vs 2006.2), and more often had a prevalent diagnosis (25% vs 19%), but had similar fitness (−0.07 vs 0.00 SD) and acceleration (0.6 vs 0.3 years); their age- and sex-adjusted fitness association was −2.35 (95% CI −3.25 to −1.44) compared with −2.12 (−2.31 to −1.93) in complete cases.

### Table S4.4c Primary model after inverse-probability weighting and multiple imputation

| Analysis | Estimate (95% CI) | n |
|---|---|---|
| Model 3, complete cases (main text) | −1.297 (−1.484 to −1.109) | 12,415 |
| Model 3 weighted by the stabilized inverse probability of a valid METs value (weights 0.76–1.63) | −1.292 (−1.484 to −1.101) | 12,415 |
| weights truncated at the 99th percentile | −1.293 (−1.484 to −1.101) | 12,415 |
| Model 3 after multiple imputation of missing covariates | −1.305 (−1.482 to −1.129) | 13,037 |
| nine-biomarker acceleration, same imputations | −0.170 (−0.278 to −0.061) | 13,037 |
| Q5 vs Q1, same imputations | −3.48 (−4.04 to −2.92) | 13,037 |
| Model 3 after imputation of six-biomarker acceleration and covariates among all exercise-tested participants (auxiliaries: the nine winsorized biomarkers) | −1.276 (−1.452 to −1.101) | 14,150 |

Note. Years of six-biomarker acceleration per SD higher fitness. The fraction of missing information for the fitness coefficient was 0.0005 after covariate imputation and 0.052 after the extended imputation. The extended imputation imputes a derived outcome for the 1,113 participants without a biological-age estimate and is shown as a bound rather than a primary estimate.

### Table S4.5 Six-biomarker KDM trained on NHANES III ages 20–75 compared with ages 30–75

| Quantity | Main-text clock (NHANES III 30–75) | Re-estimated clock, 30–75 | Re-estimated clock, 20–75 |
|---|---|---|---|
| NHANES III training sample (nonpregnant, complete biomarkers) | 10,187 | 10,187 | 13,228 (6,329 men, 6,899 women) |
| KDM scale parameter $s^2BA$, men / women | — | 675 / 852 | 679 / 777 |
| Correlation with re-estimated 30–75 clock, all visits | — | 1 | 0.989 |
| Mean biological age minus chronological age, ages 20–29 / 60–75 (years) | −5.8 / −10.7 | −5.6 / −10.0 | −5.7 / −8.4 |
| Model 3, primary sample (n = 12,415) | −1.297 (−1.484 to −1.109) | −1.312 (−1.496 to −1.127) | −1.309 (−1.498 to −1.121) |
| in SD units of acceleration | −0.123 | −0.126 | −0.123 |
| Model 3, restricted sample (n = 9,070) | −1.032 (−1.232 to −0.832) | −1.065 (−1.262 to −0.867) | −0.998 (−1.194 to −0.802) |
| Q5 vs Q1, primary sample | −3.47 (−4.05 to −2.88) | −3.48 (−4.05 to −2.90) | −3.51 (−4.10 to −2.92) |
| Ages 20–29 (n = 1,228) | −0.41 (−0.90 to 0.08) | −0.40 (−0.88 to 0.09) | −0.37 (−0.84 to 0.11) |
| Ages 30–39 (n = 2,721) | −1.00 (−1.35 to −0.66) | −1.02 (−1.36 to −0.68) | −0.90 (−1.24 to −0.55) |
| Ages 40–49 (n = 4,097) | −1.63 (−1.95 to −1.32) | −1.66 (−1.97 to −1.35) | −1.67 (−1.99 to −1.35) |
| Ages 50–59 (n = 3,372) | −1.24 (−1.66 to −0.81) | −1.24 (−1.66 to −0.82) | −1.32 (−1.75 to −0.88) |
| Ages 60–75 (n = 997) | −2.18 (−3.01 to −1.36) | −2.11 (−2.91 to −1.30) | −2.32 (−3.15 to −1.48) |
| Fitness × age interaction (per decade) | −0.27 (−0.44 to −0.10); p = 0.002 | −0.26 (−0.42 to −0.09); p = 0.002 | −0.34 (−0.51 to −0.17); p < 0.001 |
| Model 3 excluding ages 20–29 (n = 11,187) | −1.398 (−1.600 to −1.196) | — | −1.414 (−1.618 to −1.210) |

| | | | |
| --- | --- | --- | --- |
| Within-person fixed-effects estimate (5,010 participants; 13,026 observations) | −0.106 (−0.342 to 0.129) | −0.185 (−0.421 to 0.051) | −0.188 (−0.427 to 0.051) |

Note. Years of acceleration per SD higher fitness (95% CI, HC3 standard errors) unless stated; age-group models include age and age squared within the stratum. The main-text clock is the original NHANES III-trained estimate used throughout the manuscript; the re-estimated clocks were refitted with the BioAge package on the same six winsorized biomarkers so that the two training ranges can be compared like for like (the re-estimated 30–75 clock correlates 0.994 with the main-text acceleration measure). The re-estimated clocks used wide-range CRP with high-sensitivity CRP where missing, whereas the main-text clock used high-sensitivity CRP. KDM, Klemera–Doubal method; NHANES III, Third National Health and Nutrition Examination Survey.
